# Enhanced prediction and understanding of genetic and electrophysiological factors of heart failure using a self-supervised-encoder-based single-lead AI-ECG model

**DOI:** 10.64898/2026.12.14.26370412

**Authors:** Eduardo Caballero, Sara Artal, Josseline Madrid, Antonio Miguel, Daniel B. Kramer, Jonathan W. Waks, Fu Siong Ng, Juan Pablo Martínez, Patricia B. Munroe, Julia Ramírez

## Abstract

**Background and aims:** Artificial-Intelligence enabled electrocardiogram (AI-ECG) models have shown promise predicting heart failure (HF), but rarely explore the biological mechanisms underlying their predicted outputs. We aimed to leverage a self-supervised encoder to optimise long-term HF prediction, and utilize this prediction to determine its genetic architecture.

**Methods:** Two AI-ECG models were trained on 81,193 UK Biobank participants: a fully supervised model, and a self-supervised-encoder-based model incorporating a block pre-trained on 1,689,359 unlabelled ECGs. Models were trained to predict incident HF at 8 future timepoints (1 to 12 years), using lead-I ECGs; and evaluated in a held-out test set (N=20,299) and externally in a secondary care dataset from the Beth Israel Deaconess Medical Center (N=122,728). The best-performing prediction was used as a continuous phenotype for a genome-wide association study (GWAS); bioinformatic analyses were performed to explore underlying electrophysiology.

**Results:** The self-supervised-encoder-based model showed higher discrimination than the fully supervised, yielding a mean increase in the time-dependent area under the receiver-operating characteristic curve in the test set of 0.048. Eight-year discrimination was highest at 0.829 (95%CI: 0.796-0.858) in the held-out test set, and 0.724 (95%CI: 0.719-0.730) in external validation. GWAS identified 36 independent signals across 30 loci, 34 signals were previously linked to HF, ECG traits or both. 61 genes were prioritised including, HSPB7, TTN, NKX-5, PLN, CAV1, GATA4, BAG3 and ATP2A2 previously reported associated with HF.

**Conclusions:** A self-supervised-encoder-based single-lead AI-ECG model improved long-term HF prediction. Genetic analyses using this prediction informed on mechanistic pathways underlying the electrophysiological substrate of HF.

## 1. Introduction

Heart failure (HF) is a major cause of cardiovascular mortality, affecting > 56 million individuals worldwide, with an expected 5-year survival rate under 50% [1]. Its prevalence is expected to rise significantly due to aging population [1, 2]. Traditional HF assessments rely on patient history or clinical exams, which are costly, time-consuming, and mostly limited to symptomatic cases [1-3]. Both reduced (HFrEF) and preserved (HFpEF) ejection fraction subtypes, are treatable when detected early, significantly improving prognosis and quality of life, while reducing the economic burden to the healthcare sector [1-4].

Artificial intelligence-enabled ECG (AI-ECG) models have demonstrated the ability to detect and predict HF [5-7], extracting morphological subtleties that might be missed by conventional ECG metrics [8]. Still, most models rely on 12-lead ECG recordings, limiting the applicability of models to clinical settings where these recordings are available [4, 8, 9]. Furthermore, the performance of AI-ECG prediction models depends on access to large, well-annotated cohorts with long term follow-up and, ideally, a balanced case-control ratio. However, these conditions are rarely possible, limiting the generalizability and clinical translation [7, 8]. Self-supervised models have emerged as a way to improve performance by utilizing large databases without the need of labels. By pre-training an encoder on a large amount of unlabelled ECG data, the model learns meaningful features that can be used to enhance the predictive performance of task-specific AI-ECG models, as shown previously [8].

Most AI-ECG models provide limited to no insight into the biological mechanisms underlying predicted outputs [5, 8]. Genome-wide association studies (GWAS) have previously informed on the biological pathways underlying HF [10, 11]. While GWAS cannot directly explain the internal decision process of AI-ECG models, they can help biologically characterize the phenotypes they derive from the ECG. Performing a GWAS on the AI-ECG model’s HF prediction may therefore reveal whether this learned phenotype is associated with genetic variation related to cardiac electrophysiology, structure, or HF susceptibility, as well as identify additional pathways that are currently unknown, advancing mechanistic understanding of HF risk.

We compared the performance of two AI-ECG models for long-term prediction of HF, using only lead-I ECG recordings, one purely supervised model and a similar one with a pre-trained encoder block. We then performed a GWAS on the strongest AI-ECG HF prediction to investigate the electrophysiological mechanisms underlying risk.

## 2. Materials and methods

### 2.1 Study design and data sources

For AI-ECG model development and internal validation, we combined two UK Biobank cohorts (application 8256, the study was approved by an institutional review committee and all subjects gave informed consent) totalling 121,941 subjects: a Cardio Test cohort (Supplementary materials), with15 seconds resting ECGs, and an Imaging study cohort, with 12-lead resting ECGs, using only lead-I from both cohorts.

For external validation, we used a secondary care dataset from Beth Israel Deaconess Medical Center (BIDMC), composed of 1,163,401 12-lead ECG recordings from 189,539 patients. Details on pre-processing of ECGs on supplementary materials.

Subjects were excluded if they had prevalent HF, had less than one year of follow-up data, or had no good-quality ECGs (more than three seconds of recording and a peak-to-peak voltage of more than 0.25 mV and less than five mV). For participants with multiple good-quality ECGs, the earliest recording was used. In BIDMC subjects were additionally excluded if they had a HF diagnostic less than 90 days after the recording. After exclusion criteria, 101,492 participants were included from UK Biobank and 122,728 from BIDMC (Figure 1).

**Figure 1.**
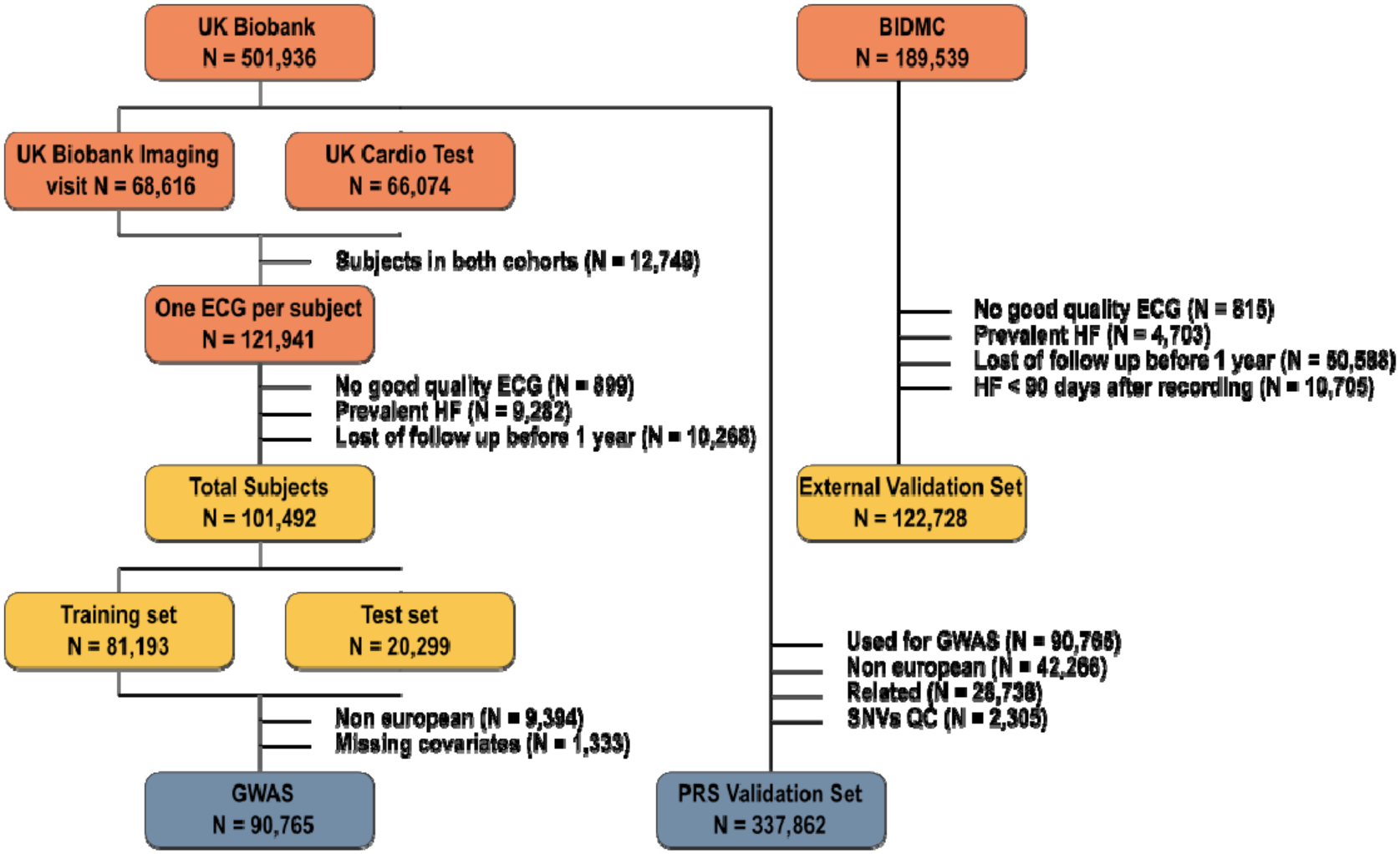
Flow chart of study population, excluded subjects, and total subjects used in the train set, held-out test set, external validation set and genetic and bioinformatic analyses.

Genetic and bioinformatic analyses were performed using the same subjects from UK Biobank, additionally excluding individuals with non-European ancestry, and subjects with missing data from covariates to be used during GWAS, leading to a total of 90,765 subjects. Participants were genotyped by UK Biobank with the Applied Biosystems (Affymetrix) UK BiLEVE Axiom Array or the UKB AxiomTM Array. Imputation was done with the Trans-Omics for Precision Medicine (TOPmed) reference panel [12].

### 2.2 AI-ECG model architectures

We developed two AI-ECG models designed to take three-second ECG segments and generate predictions at eight timepoints; one, two, three, four, six, eight, ten and twelve years after ECG recording. The architecture of both models consisted of three primary blocks: an encoder, to generate a representative vector of the ECG; an attention pooling layer, which weights the time frames before averaging; and a prediction layer, to generate the risk predictions at the eight specified timepoints. The models differed primarily on the encoder. In the fully supervised model, this block consisted of five one-dimensional convolutional layers; while the self-supervised-encoder-based included a pre-trained self-supervised feature extractor, followed by four convolutional layers (Figure 2; full architectures in supplementary figure S1). This feature extractor was pre-trained using a contrastive predictive coding [13] approach on 1,689,359 publicly available lead-I ECG recordings (Artal et al. Under review, supplementary materials, supplementary table S2).

**Figure 2.**
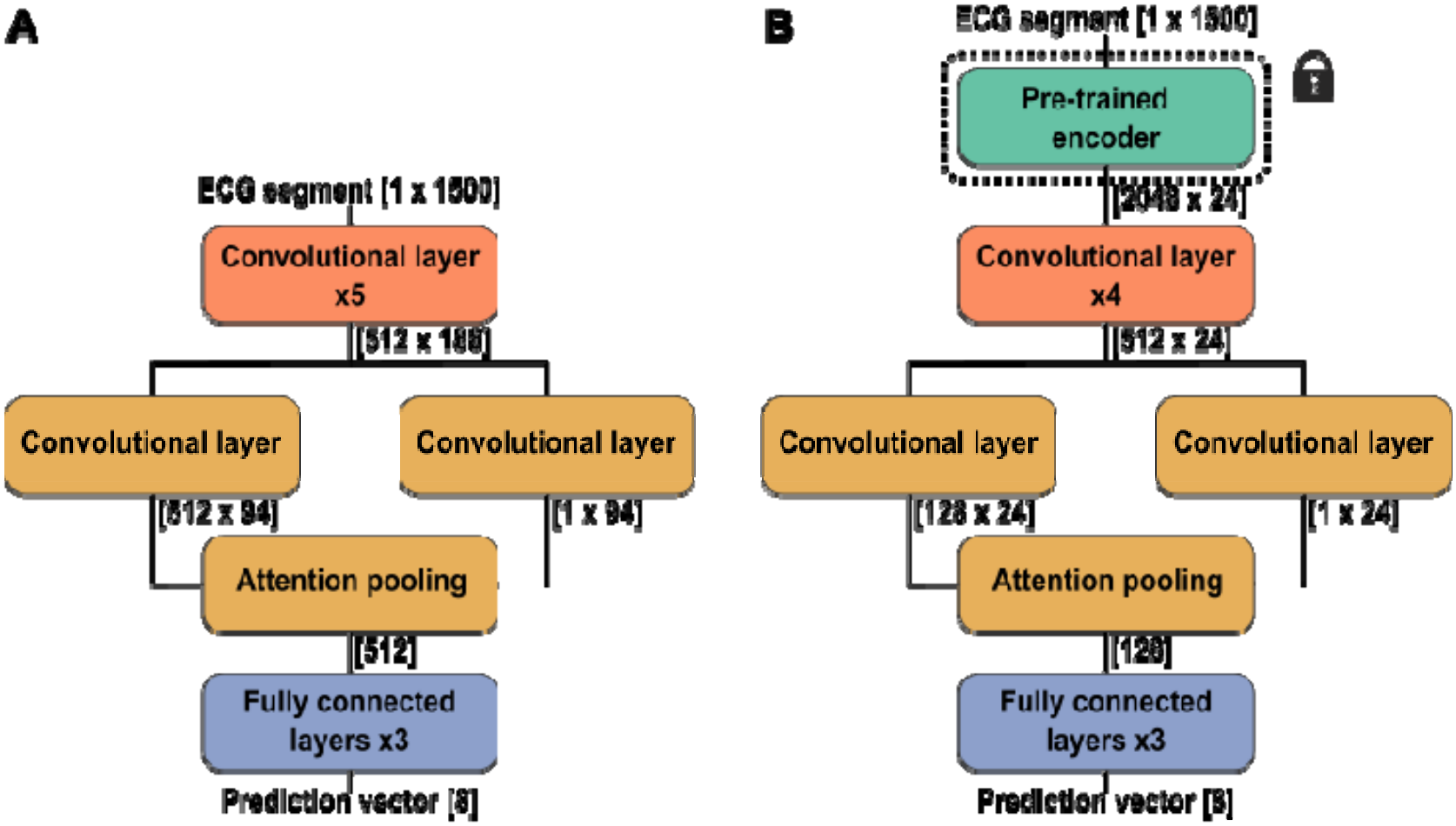
Architecture of AI-ECG models for HF risk prediction. A) Architecture of fully supervised model. B) Architecture of self-supervised-encoder-based model. The dashed rectangular box represents the self-supervised, pretrained frozen encoder. Numbers in brackets indicate layer dimensions.

### 2.3 Model training, cross-validation and ensembling

The 101,492 ECG recordings from UK Biobank were split into a training set containing 80% (81,193 recordings) and a held-out test set comprising the remaining 20% (20,299 recordings, Figure 1).

Since the follow-up duration varied across participants, subjects were tracked until their date of incident HF diagnosis or censoring date (supplementary materials). To deal with censoring during training, we implemented a masked binary cross-entropy loss function, adapted for time-to-event outcomes, similar to Gensheimer’s et al. [14], to take into account subjects up until their censoring date.

An ensembling strategy was utilised to train 1000 distinct models to reduce the variance of the prediction and the effect of class imbalance (Supplementary materials).

To generate predictions from a lead-I ECG of any duration, full recordings were fed into the 1,000 generated models; each model partitioned the signal into 3-second segments with a 75% overlap, evaluated each segment, and averaged the segment-level outputs to yield a single 8-timepoint prediction vector per recording (supplementary figure S3).

### 2.4 Calibration and performance evaluation

Since the training dataset was artificially balanced, raw model outputs overestimate the HF risk. To correct this effect, we fitted an isotonic regression calibration model using the training set predictions; this model was then applied to the held-out test set, and external validation set predictions.

AI-ECG model performance was evaluated using the time-dependent area under the receiver operating characteristic curve (AUC-ROC), the time-dependent average precision (AP) score and the time-dependent fold enrichment. To evaluate the overall accuracy of the prediction after calibration we used the Brier score. 95% confidence intervals (CI) were calculated using a stratified bootstrap strategy with 1000 iterations.

### 2.5 Survival analysis

Survival analysis was performed on both the held-out test set and the external validation cohort. Subjects were stratified into risk groups based on the AI-ECG HF prediction at the timepoint that yielded the highest AUC-ROC. Kaplan-Meier curves were generated, comparing the risk of subjects in the top quintile (highest 20% risk) and the remaining cohort (bottom 80%). Univariate Cox proportional hazards regression models were then fitted to calculate hazard ratios (HR), utilizing the same risk-group comparison.

### 2.6 Attention analysis

From the attention-pooling block in the self-supervised-encoder-based model, we calculated the centre of mass of the attention distribution for each subject to determine where the attention lies within the cardiac cycle. Probability density functions were then computed across the risk groups (top 20% predicted risk against the remainder of the population). Individual attention maps from randomly selected subjects within each group were generated and overlaid on their respective median ECG to visualize subject-level attention maps.

### 2.7 Genome-wide association study of the AI-ECG HF prediction

As a continuous phenotype for the GWAS, we used the AI-ECG year-prediction that yielded the highest AUC-ROC in the held-out test set from UK Biobank. Due to the non-normal distribution of the predictions, the SoftMax transformation was inverted back onto a continuous scale, which was subsequently normalized via a rank-based inverse normal transformation [15].

The covariates included were sex, standardized age, standardized Body Mass Index (BMI), standardized RR interval, height, genetic array used for genotyping, cohort (cardio test or imaging study), and the first ten genetic principal components.

We used the software REGENIE, version 4.1 [16], to perform the GWAS with the 90,765 subjects from UK Biobank. Single nucleotide variants (SNVs) with minor allele frequency (MAF) < 0.01 and INFO score < 0.3 were discarded. The heritability was calculated using the software Linkage Disequilibrium Score Regression version v2.0.0 [17]. A conditional analysis was performed to identify secondary independent signals using Genome-wide Complex Trait Analysis (GCTA), version 1.95.0 [18]. A SNV was considered as tagging a secondary signal if it met the following criteria: P-value < 1×10^-6^, ratio of the -log_10_(P) values of the SNV, and the lead SNV in the region < 1.5; and a linkage disequilibrium (LD) between the two SNVs < 0.1 [19].

Loci were defined as ±500kb from each independent signal, and boundaries of a locus were expanded an additional ±50kb from SNVs with an LD of more than 0.4 to the lead SNV.

### 2.8 Gene prioritisation and functional annotation

We prioritised candidate genes for each independent signal using a consensus-based approach integrating results from five methods and providing a score. First, we identified the nearest gene, annotated using the TxDb.Hsapiens.UCSC.hg38.knownGene R package, version 3.20.0 [20]. Second, we used the Polygenic Priority Score (PoPS), version 0.2, which integrates GWAS results with gene expression and biological pathway data to prioritise likely causal genes [21]. Third, we selected genes containing missense variants annotated via the Ensembl Variant Effect Predictor (VEP) online tool [22]. Finally, spatial and regulatory evidence was provided by colocalisation of expressed quantitative trait locus (eQTL) in cardiac tissues [23]. Variants were also mapped to target gene promoters using Hi-C long-range chromatin interactions in cardiovascular tissues, and filtered using RegulomeDB rank ≤ 2b [24, 25]. The gene with the highest score was selected as a candidate gene for each signal. If two or more genes received an equal score, all were retained as candidates. Prioritised genes were looked up in the Mouse Genome Informatics (MGI) [26] and Online Mendelian Inheritance in Man (OMIM) [27] public databases to check for support of association with cardiovascular phenotypes. Finally, Gene Ontology Biological Processes (GO-BP) were investigated using the Functional Mapping and Annotation of Genome-Wide Association Studies (FUMA GWAS) online platform [28].

Finally, look-ups were performed in the GWAS catalog to identify previously reported association with HF or ECG traits of the SNVs or its proxies (r2>0.1) [29].

### 2.9 Sensitivity and comparative genetic analyses

To assess whether the continuous AI-ECG prediction offers superior insights into genetic discovery for HF than a conventional case-control GWAS, we performed two additional GWAS using the same study population and prediction horizon. First, we conducted a GWAS using the AI-ECG HF prediction among individuals who remained uncensored at the timepoint of best predictive performance (N=58,768). Second, we performed a GWAS in the same individuals using a binary phenotype based on HF incidence at that same timepoint.

### 2.10 Polygenic Risk Scores

Finally, a Polygenic Risk Score (PRS) was constructed using the software PRSice version 2.3.5 [30]. We used the independent SNVs and included sex, age, and the first 10 genetic principal components as covariates. We selected subjects from UK Biobank that were not included in the previous genetic and bioinformatic analyses, excluding subjects with non-European ancestry, with any missing covariates, and related individuals (kinship coefficient>0.0884), leading to a total of 337,862 subjects (Figure 1). We evaluated the association between the PRS and HF at any timepoint using a multivariable Cox proportional hazards model, adjusting by the same covariates used for the development of the PRS. To evaluate risk stratification, participants in the highest PRS quintile were compared to those in the lowest quintile, Kaplan-Meier curves were generated to compare groups.

## 3. Results

### 3.1 Cohort characteristics and event rates

From the 101,492 ECG recordings from UK Biobank, we split into a held-out test set comprising 20% (20,299 recordings) and a training set containing the remaining 80% (81,193 recordings). At 12 years, the event rate was 2.0% in the training set and 1.77% in the test set. This represented the only significant difference between partitions (p=0.034) across all evaluated covariates. External validation was performed in BIDMC using a total of 122,728 subjects. Details on demographics and event rates in supplementary table S3.

### 3.2 Predictive performance and calibration of the AI-ECG models

In the held-out test set from UK Biobank, the self-supervised-encoder-based model consistently outperformed the fully supervised model, yielding a mean AUC-ROC increase of 0.048. This improvement was statistically significant at all timepoints except at one-year prediction (p<0.05). Performance achieved its highest discrimination at the 8-year prediction, reaching an AUC-ROC of 0.829 (95%CI: 0.796-0.858). AP score and fold-enrichment metrics showed statistically significant improvements at year one and across all long-term horizons from year six through year twelve (p<0.05). The self-supervised-encoder-based model yielded an average 9.91-fold enrichment over baseline HF prevalence, compared with the average 7.18-fold enrichment observed in the fully supervised model (Figure 3A-3C, supplementary tables S4-S6).

**Figure 3.**
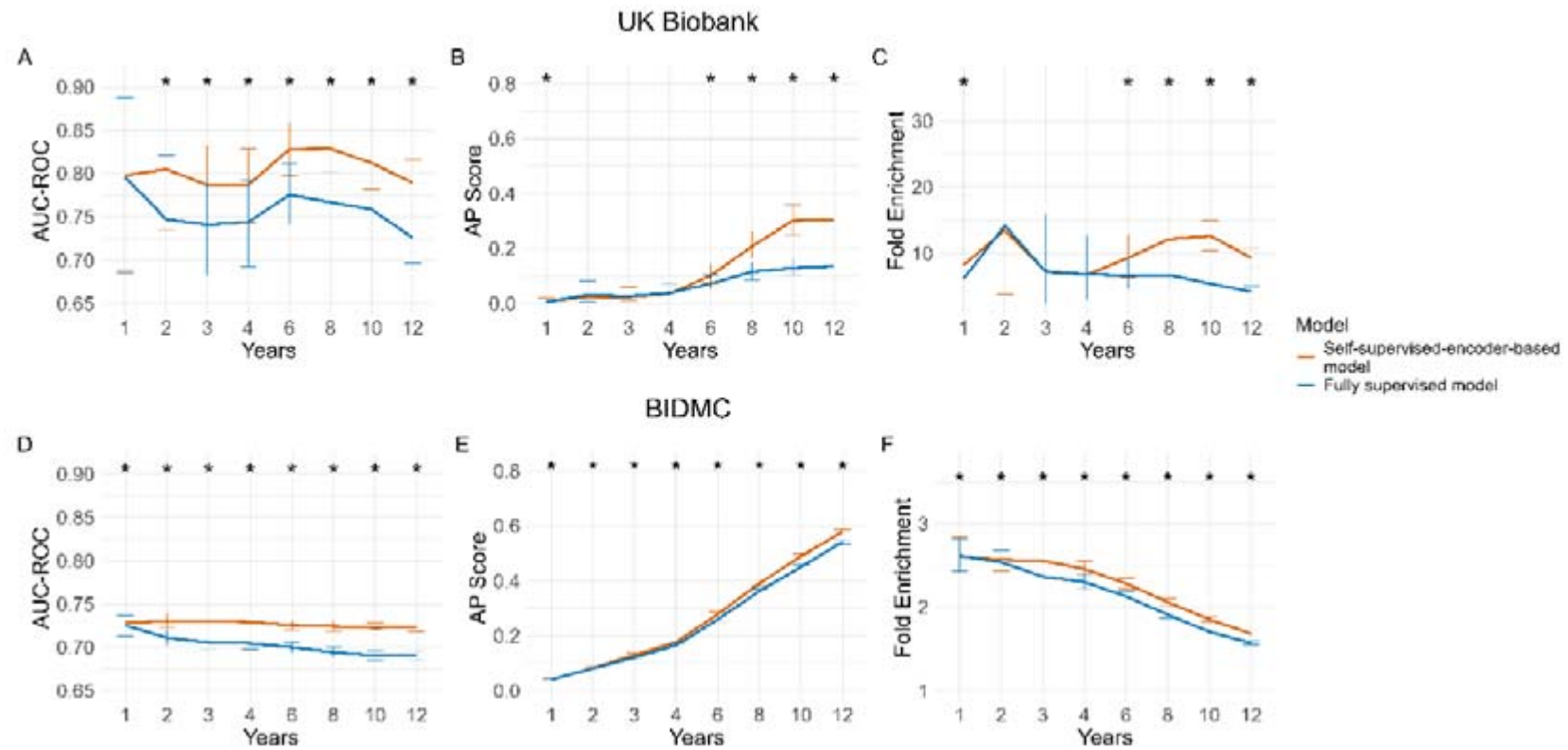
Model performance comparison. (A–C) Performance in UK Biobank held-out test set: A) AUC-ROC, B) AP score, and C) Fold Enrichment. (D–F) Performance in external validation in BIDMC: D) AUC-ROC, E) AP score, and F) Fold Enrichment. Lines represent mean metric values; vertical lines denote 95% confidence intervals. Asterisks indicate statistical significance between models (p < 0.05). Orange lines represent the self-supervised-encoder-based model. Blue lines represent the fully supervised model.

External validation in BIDMC demonstrated strong model generalizability. The self-supervised-encoder-based model significantly outperformed the fully supervised model across all three metrics at every timepoint (p<0.05). At the 8-years timepoint, the model maintained good discrimination with an AUC-ROC of 0.724 (95%CI: 0.719-0.730) and achieved an average 2.06-fold enrichment over prevalence (Figure 3D-3F, supplementary tables S4-S6).

The calibrated predicted probabilities aligned closely with observed HF incidence, yielding a Brier score for the self-supervised-encoder-based model of 0.015 (95%CI: 0.014-0.016) at the 8-year endpoint. In the external validation set this score was 0.143 (95%CI: 0.141-0.144). (Supplementary figure S4, supplementary table S7).

### 3.3 Survival curves and attention-weight visualisation

Univariate Cox proportional hazards regression showed good risk stratification across both cohorts. The high-risk quintile showed an elevated risk when compared with the remainder of the population with a HR of 5.51 (95%CI: 4.32-7.04) in the UK Biobank held-out test set and 3.42 (95%CI: 3.31-3.53) in the BIDMC external validation set (Figure 4).

**Figure 4.**
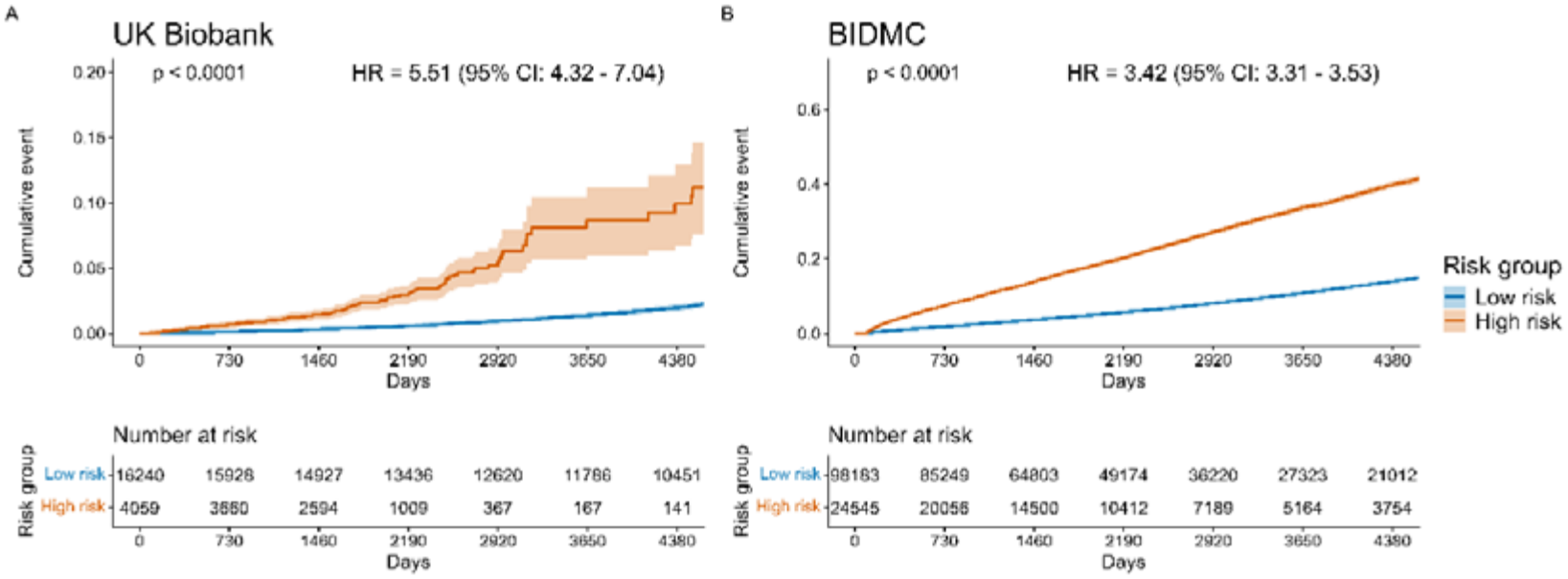
Kaplan-Meier survival curves and corresponding number at risk, using the AI-ECG risk prediction from the self-supervised-encoder-based model at 8 years. A) Kaplan-Meier curve from UK Biobank held-out test set. B) Kaplan-Meier curve from BIDMC external validation set. Orange lines represent the high-risk group, the highest quintile; Blue lines represent the low-risk group, the remainder of the population.

The attention maps showed that the centre of mass of the attention usually lies between the S-wave and the T-peak for both risk-groups (Figure 5). When analysing the temporal standard deviation, we found that the attention maps from the low-risk group were in average 220.9 ms (95%CI: 220.5 ms-221.4 ms), while in the high-risk group 219.3 ms (95%CI: 218.6 ms-220.1 ms, p<0.001). Individual level attention maps from random subjects from both groups are shown in supplementary figure S5.

**Figure 5.**
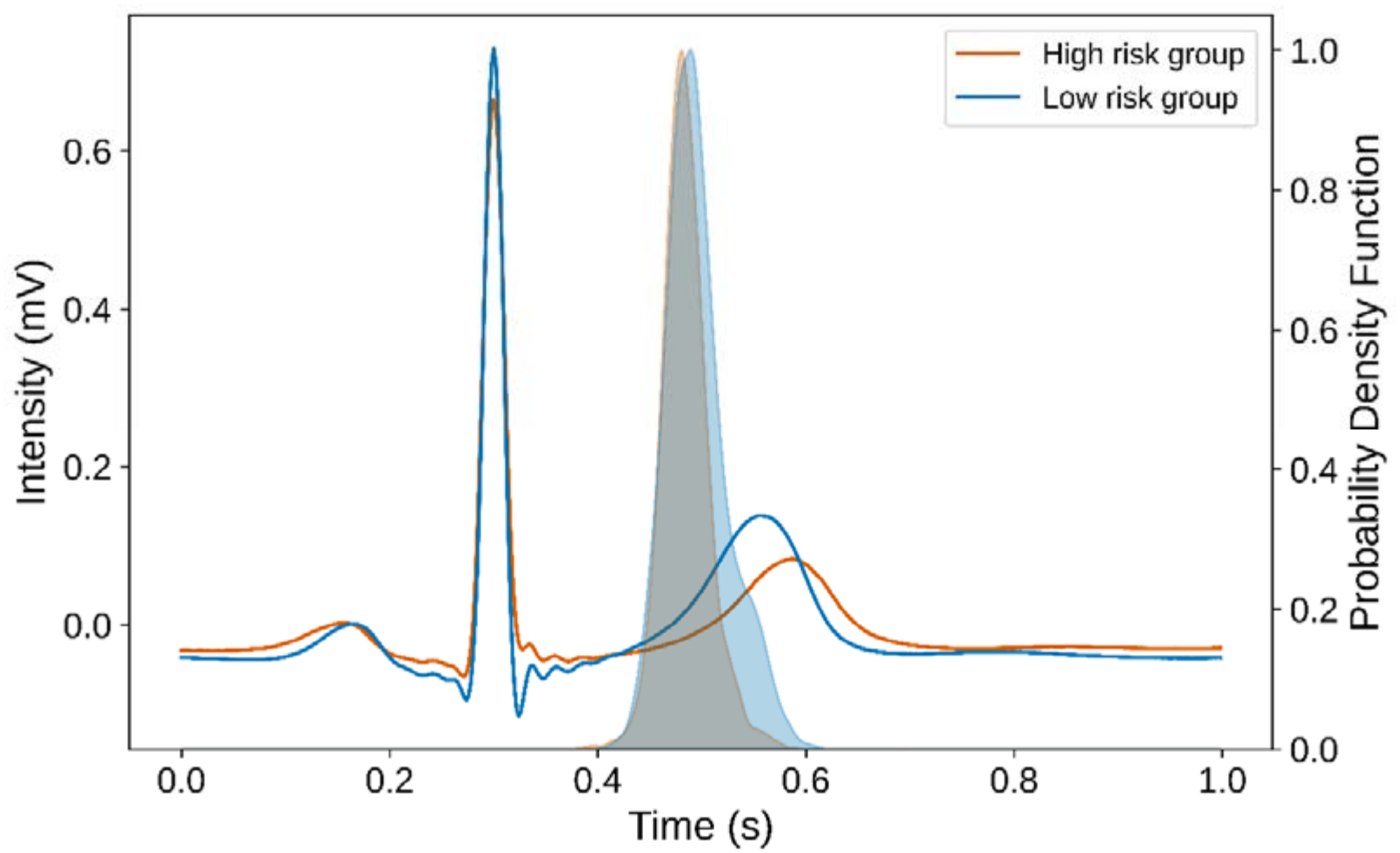
Probability density functions of attention map centres of mass. Density distributions are shown for the low-risk group (blue) and high-risk group (orange), overlaid on their respective median ECG waveforms.

### 3.4 Genetic architecture of the AI-ECG HF risk score

We identified 36 independent signals at 30 loci associated with the prediction generated by the self-supervised-encoder-based AI-ECG HF model at eight years (supplementary figure S6). The heritability was 8.4% (SE=0.9%). The genome-wide significant regions and selected candidate genes are provided in Table 1. Full results from bioinformatic analyses in supplementary tables S8-S12.

**Table 1.** Lead SNPs from the GWAS on the 8 years AI-ECG HF prediction. Candidate genes are selected as the one prioritized by more methods, when tied all are selected. * Indicates ECG association, + indicates HF association.

| **Genomic position** | **rsID** | **Reference Allele** | **Effect Allele** | **MAF** | **Beta** | **P** | **Candidate genes** |
|---|---|---|---|---|---|---|---|
| **PRIMARY SIGNALS** |  |  |  |  |  |  |  |
| 1:2212668 * | rs2503715 | C | G | 0.62 | -0.02 | 8.87E-09 | SKI, FAAP20 |
| 1:15857317 * + | rs61782193 | A | G | 0.26 | 0.029 | 1.78E-09 | SPEN, HSPB7, C1orf64, CLCNKB, FBLIM1 |
| 1:40785289 * | rs116015634 | C | A | 0.19 | -0.03 | 4.56E-11 | KCNQ4 |
| 1:45966433 * + | rs7520050 | C | T | 0.12 | -0.03 | 4.38E-11 | MAST2 |
| 1:61431476 * + | rs4915741 | C | A | 0.37 | -0.02 | 1.2E-17 | NFIA |
| 1:162122046 * | rs16827674 | A | G | 0.86 | -0.03 | 4.71E-10 | NOS1AP |
| 1:168722662 * | rs678629 | C | T | 0.02 | -0.07 | 1.47E-15 | DPT, NME7 |
| 2:36417085 * + | rs3821160 | G | A | 0.28 | -0.02 | 3.97E-08 | CRIM1 |
| 2:178676675 * + | rs71023451 | T | C | 0.91 | 0.062 | 7E-11 | TTN |
| 2:219637645 * | rs635311 | T | TTAAC | 0.77 | -0.03 | 3.31E-08 | SLC4A3 |
| 3:14231414 * + | rs4684185 | C | T | 0.49 | -0.02 | 4.03E-09 | LSM3, WNT7A |
| 4:113523590 * + | rs6816233 | A | G | 0.72 | -0.02 | 1.76E-13 | CAMK2D |
| 5:173213277 * | rs55676951 | T | A | 0.37 | 0.019 | 9.56E-09 | NKX2-5 |
| 6:36678191 *+ | rs730506 | A | G | 0.79 | -0.03 | 1.26E-10 | DINOL, CDKN1A |
| 6:117168041 * | rs1880782 | A | T | 0.46 | -0.03 | 1.13E-25 | VGLL2 |
| 6:118346359 * + | rs11153730 | T | C | 0.75 | 0.037 | 4.09E-19 | SLC35F1, PLN |
| 7:116558567 * + | rs1997571 | C | T | 0.41 | 0.019 | 1.19E-08 | CAV1 |
| 8:11950572 * | rs73195040 | T | G | 0.79 | 0.025 | 8.41E-11 | LOC112268017, GATA4, C8orf49, NEIL2 |
| 10:119666800 * + | rs7095308 | A | AG | 0.18 | -0.03 | 1.66E-10 | BAG3 |
| 11:2463573 * | rs2074238 | G | C | 0.63 | 0.017 | 1.25E-27 | KCNQ1 |
| 11:61847123 * | rs2845572 | A | C | 0.77 | -0.02 | 3.13E-08 | FADS2, CPSF7, INCENP, BEST1 |
| 12:24442258 * | rs7307613 | C | G | 0.3 | 0.02 | 7.3E-11 | SOX5 |
| 12:56716008 * | rs2958149 | C | T | 0.34 | -0.02 | 1.78E-10 | NAB2, NACA |
| 12:110577718 * | rs113754228 | T | A | 0.26 | 0.027 | 1.16E-12 | PPTC7, ATP2A2, C12orf76, TCHP, IFT81, ANAPC7, IFT81, VPS29, RAD9B, FAM216A |
| 13:73946049 * + | rs1886512 | A | G | 0.25 | -0.02 | 4.1E-08 | KLF12 |
| 15:41958353 | rs1704407 | G | T | 0.4 | 0.035 | 9.16E-11 | EHD4 |
| 16:11594023 * | rs7187498 | C | G | 0.7 | 0.026 | 2.64E-17 | LITAF |
| 16:58581755 * | rs9924805 | G | C | 0.2 | -0.03 | 1.91E-22 | CNOT1 |
| 18:44844629 * | rs1126225 | G | A | 0.59 | -0.02 | 7.49E-09 | SETBP1 |
| 19:3369574 * | rs11085015 | T | C | 0.29 | 0.024 | 3.56E-09 | NFIC |
| **SECONDARY SIGNALS** |  |  |  |  |  |  |  |
| 1:2181138 | rs262692 | G | A | 0.23 | -0.02 | 3E-07 | SKI, PRKCZ |
| 1:169096038 * | rs1200119 | A | C | 0.43 | 0.022 | 1.15E-09 | DPT, NME7 |
| 1:169119441 * | rs2143290 | T | A | 0.5 | -0.03 | 2.26E-08 | ATPB1, NME7 |
| 2:178901321 * + | rs7602042 | G | A | 0.08 | -0.03 | 3.02E-07 | CCDC141, TTN |
| 6:117303435 * | rs210966 | A | C | 0.71 | -0.02 | 2.35E-13 | ROS1, VGLL2 |
| 16:58423423 * | rs7186158 | T | C | 0.49 | 0.029 | 1.13E-09 | LINC02137, CNOT1, NDRG4 |

Across the 30 loci, 61 genes were prioritised. Among these, eight genes (*HSPB7, TTN, NKX-5, PLN, CAV1, GATA4, BAG3* and *ATP2A2)* were related to HF in humans or mouse models within MGI. Eighteen additional genes had been previously associated with broader cardiovascular traits or diseases in mutant mouse models. Search within OMIM revealed 15 genes with known gene-phenotype associations for cardiovascular conditions (Supplementary table S13).

FUMA identified 14 significantly enriched GO-BP associated with the AI-ECG HF prediction. The top three ranked processes were: regulation of striated muscle contraction (p=1.64×10^-6^), regulation of heart contraction (p=6.25 ×10^-6^) and regulation of blood circulation (p=7.56×10^-6^). The remainder were also directly or indirectly related to cardiac and muscle contraction or blood circulation, supporting the biological relevance of the genomic architecture captured by the AI-ECG model (Supplementary Figure 7).

The look up of the 36 independent signals and proxies in the GWAS Catalog revealed 34 signals previously reported to be associated with HF or an ECG trait (such as QT interval, QRS Amplitude, or ECG morphology); 14 with both HF and ECG traits, and 20 exclusively with ECG traits. The remaining two signals showed no prior reported associations with either trait group (Supplementary table S14).

In the sub-cohort of individuals uncensored at eight years (N=58,768), the GWAS identified ten genome-wide significant loci, all of them a subset from the 30 loci from the original full cohort GWAS (Supplementary Table S15). When looking up these lead variants and variants in LD>0.1 in the GWAS catalog, all ten signals were previously reported for ECG traits and three of them also for HF. When looking for suggestive loci (p<1×10^-6^) 24 additional loci were found, from which 18 were genome-wide significant in the original full cohort GWAS. In contrast, the case-control GWAS considering HF incidence at that same 8-years timepoint, evaluated in the same cohort and number of subjects yielded no genome-wide significant loci (p<5×10^-8^) (supplementary figure S8).

### 3.5 Polygenic Risk Scores

The multivariable Cox proportional hazards model on the PRS, significantly separated high and low risk quintiles; individuals in the highest quintile had a greater risk of HF compared to those in the lowest quintile (HR=1.10, 95%CI: 1.05-1.16, p<0.005). Kaplan–Meier curves showed good separation between risk groups (Supplementary Figure S9).

## 4. Discussion

We developed and compared the performance of two AI-ECG models, one fully supervised, and one with a pre-trained self-supervised encoder block, to predict HF at 8 future timepoints. We then used the prediction generated by the strongest model as a phenotype for genetic and bioinformatic analyses to investigate the electrophysiological mechanisms underlying HF risk. Our main findings are: (1) the self-supervised-encoder-based AI-ECG model outperformed the purely supervised one in predicting long-term incident HF, and (2) utilizing this AI-ECG HF prediction as a phenotype, GWAS revealed genetic loci mapping electrophysiological and structural candidate genes, informing on the mechanistic pathways underlying the electrophysiological substrate of HF.

The encoder block from the self-supervised-encoder-based model, showed the capacity to learn morphological features relevant for HF with a stronger predictive value than those extracted using the purely supervised model. Previous work has shown that self-supervised ECG representations can capture clinically relevant morphological information across a range of downstream tasks (Artal et al. Under review) [8]. Moreover, relying only on lead-I ECG data enhances the model’s practical applicability, enabling wearable-based early risk identification and scalable population screening [4, 8, 9].

Cox proportional hazards regression demonstrated improved robust, long-term risk stratification years before clinical diagnosis. Importantly, the validation in a diverse secondary-care cohort supported the generalizability of this model, maintaining stability despite differences in baseline population characteristics. Post-calibration predicted probabilities closely mirrored observed incidence, underscoring the model’s clinical utility. Notably, our single-lead model achieved comparable performance to 12-lead AI-ECG models developed for HF prediction, such as the one presented by Khurshid et al., or Desai et al. [6, 7], while using only lead-I ECG data.

The utility of this AI-ECG risk score is further validated by its application as a continuous phenotype in GWAS, which showed distinct biological pathways that provide clear mechanistic insights into HF. First, we identified a cluster of genes associated to cardiac electrophysiology, (*KCNQ1, NOS1AP, KCNQ4*, and *ATP1B1)*. Second, a group of genes associated with calcium handling and myocardial contraction (*CAMK2D, PLN*, and *ATP2A2)*. And finally, genes associated with myocardial susceptibility, structural cardiomyopathy, and cardiac development (*TTN, BAG3, HSPB7, NKX2-5*, and *GATA4)*. This diverse genetic architecture underlines the model’s capacity to detect subtle, heritable structural and developmental vulnerabilities before they manifest as overt clinical disease, bridging the gap between early electrical signatures and long-term risk. Additionally in all loci but one (rs1704407) we found candidate genes associated either with HF or broader cardiovascular traits; or the lead variant or a proxy was found related to ECG traits of HF.

Standard binary case-control GWAS are often limited by low event rates and require complete follow-up. In contrast, using the AI-ECG prediction as a continuous phenotype maximizes sample utilization and significantly increases statistical power. By applying this approach, we were able to identify ten genome-wide significant loci, compared to zero identified in a standard case-control GWAS on the same uncensored cohort. This strategy can complement traditional case-control GWAS to detect subtle electrophysiological and early-stage disease pathways that may remain hidden.

### 4.1 Limitations and future work

We focused on HF and did not differentiate between, HFrEF and HFpEF; evaluating these subtypes independently may reveal additional genetic mechanisms. For the genetic analyses, we only included subjects with European ancestry; further studies are required to validate these findings in more diverse cohorts.

Additionally, further research is needed to assess whether using continuous AI-ECG predictions as GWAS phenotypes can similarly help genetic discovery and uncover novel risk loci across other cardiovascular conditions.

## 5. Conclusion

This work demonstrates that integrating a self-supervised block pre-trained on large-scale unlabelled data significantly enhances the performance and robustness of AI-ECG models. By learning morphological representations without relying on diagnostic labels, this approach is able to optimise the feature extraction task, focusing the downstream efforts into improving prediction. Furthermore, using this AI-ECG prediction as a continuous phenotype, genetic analyses yielded increased statistical power and finer resolution compared with traditional binary endpoints. The candidate genes identified by bioinformatic analyses revealed, biologically plausible pathways driving HF.

Overall, our findings support the integration of deep learning models with genetic analyses to develop accurate and practical risk-prediction tools. This framework can identify high-risk, asymptomatic individuals early, allowing clinicians to initiate timely preventive strategies before the onset of HF.

## Data Availability

UK Biobank data is available upon registration (www.ukbiobank.ac.uk), for this study all analyses were done under application 8256. The BIDMC dataset is restricted due to ethical limitations.
The underlying code for this study is not publicly available but may be made available to qualified researchers on reasonable request from the corresponding author.

## Acknowledgements

The computation was performed at the High-Performance Computing Platform of the NANBIOSIS ICTS and Queen Mary’s Apocrita HPC facility, supported by QMUL Research-IT, http://doi.org/10.5281/zenodo.438045.

We acknowledge computational resources and support provided by the Imperial College Research Computing Service, http://doi.org/10.14469/hpc/2232.

This research has been conducted using the UK Biobank Resource under Application Number 8256. This work uses data provided by patients and collected by the NHS as part of their care and support.

Analyses using UK Biobank data were conducted on the Research Analysis Platform (https://ukbiobank.dnanexus.com)

## 9. Data availability

UK Biobank data is available upon registration (www.ukbiobank.ac.uk), for this study all analyses were done under application 8256. The BIDMC dataset is restricted due to ethical limitations.

## 10. Code availability

The underlying code for this study is not publicly available but may be made available to qualified researchers on reasonable request from the corresponding author.

