## Supplementary Material for "Enhanced prediction and understanding of genetic and electrophysiological factors of heart failure using a self-supervised-encoder-based single-lead AI-ECG model"

### Supplementary Materials

#### Cardio test protocol

Cardio test, where subjects underwent a bicycle stress test, consisting on three stages, resting (15 seconds), activity (six minutes) and recovery (one minute), during this test, a three-lead ECG was recorded (sampling frequency of 500 Hz).

#### ECG pre-processing

All ECGs from UK Biobank and BIDMC, used in training, test or external validation, were pre-processed with two Butterworth filters, a high-pass and a low-pass with cut-off frequencies of 0.5 and 40 Hz and orders of three and ten respectively to remove noise and baseline wander.

ECG recordings in both UK Biobank cohorts, cardio test and imaging study, were sampled at 500 Hz. ECGs in the external validation set from BIDMC, were recorded at 250 Hz, and therefore, resampled at 500Hz.

#### HF definition

According to the International Classification of Diseases codes revisions 9 and 10 (ICD-9, ICD-10) and Office of Population Censuses and Surveys Classification of Interventions and Procedures codes revision 4 of the National Healthcare Service in England, (OPCS-4 codes).

In UK Biobank, incident HF was defined as (1) a primary or secondary diagnosis recorded in the hospital inpatient records (UKB data-field 41,270), (2) HF being a primary or secondary cause of death (UKB data-fields 40,000 and 40,002), or (3) if a pacemaker or cardioverter defibrillator implantation was recorded in the hospital inpatient records (UKB data-field 41,272) with ICD9, ICD10 and OPCS4 codes. In BIDMC, it was defined only by ICD9 and ICD10 codes (Supplementary Table S1).

##### Censoring

The censoring date was defined as the earliest occurrence of any of the following events: death from any cause other than HF; the UK Biobank censoring date for hospital inpatient records; or a UK Biobank follow-up visit date where the subject self-reported a HF diagnosis, a pacemaker insertion, or a pacemaker battery change.

#### Pre-training of self-supervised feature extractor

This feature extractor was pre-trained using a contrastive predictive coding (CPC) approach. All databases used for CPC pre-training, to be used as a feature extractor, are publicly available on PhysioNet or Zenodo (supplementary table S2). Only lead-I ECG signals were included, with a total of 1,689,359 signals. All ECG used for the pre-training of the CPC model were resampled to 500 Hz using a quadrature polyphase filter. Baseline noise was removed using a fourth-order Butterworth high-pass IIR filter with a cut-off frequency of 0.3 Hz.

During pretraining, ECG segments with a Vpp outside the 0.25-5 mV range were discarded as low-quality. The same criterion was applied to the test set: 1,000 ECG signals were initially reserved for testing, of which 23 were excluded based on the Vpp of their central 7-second segment, leaving 977 signals for evaluation.

The CPC consists of 6 convolutional layers (with kernel size 3, stride 2, and 1,024 channels), a GRU layer, and a prediction head (2 convolutional layers with a ReLU in between).

#### Ensembling strategy

The training set was partitioned using ten-fold cross-validation. To mitigate the effects of the class imbalance, each fold was trained used a balanced sampling; 10,000 unique three-second ECG segments were randomly extracted from the available recordings, ensuring a balanced representation of cases, controls, and censored subjects, using the label at the 12-year follow up. To ensure model robustness, we implemented an ensembling approach. Ten distinct partitions of the training set were generated. For each partition, the training process was repeated ten times, with each iteration randomly re-sampling the three-second segments used. In total 1,000 models were trained (10 partitions x 10 folds x 10 resampling iterations, supplementary figure S2).

### Supplementary Figures

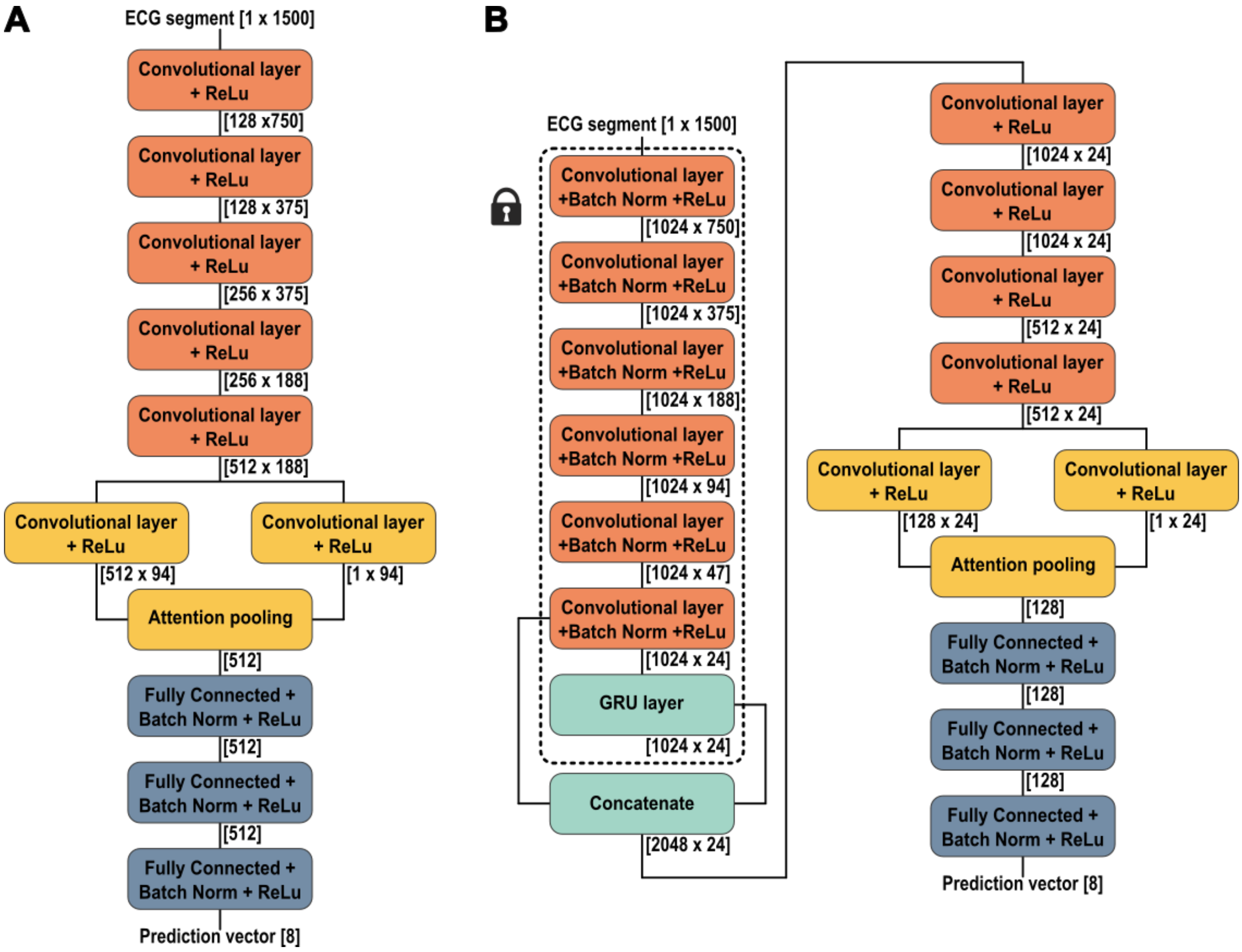



**Supplementary Figure S1.** Detailed Architectures of AI-ECG models for HF risk prediction. A) Detailed architecture of fully supervised model. B) Detailed architecture of self-supervised-encoder-based model. The dashed rectangular box represents the self-supervised, pretrained frozen encoder. Numbers in brackets indicate layer dimensions. 27.253

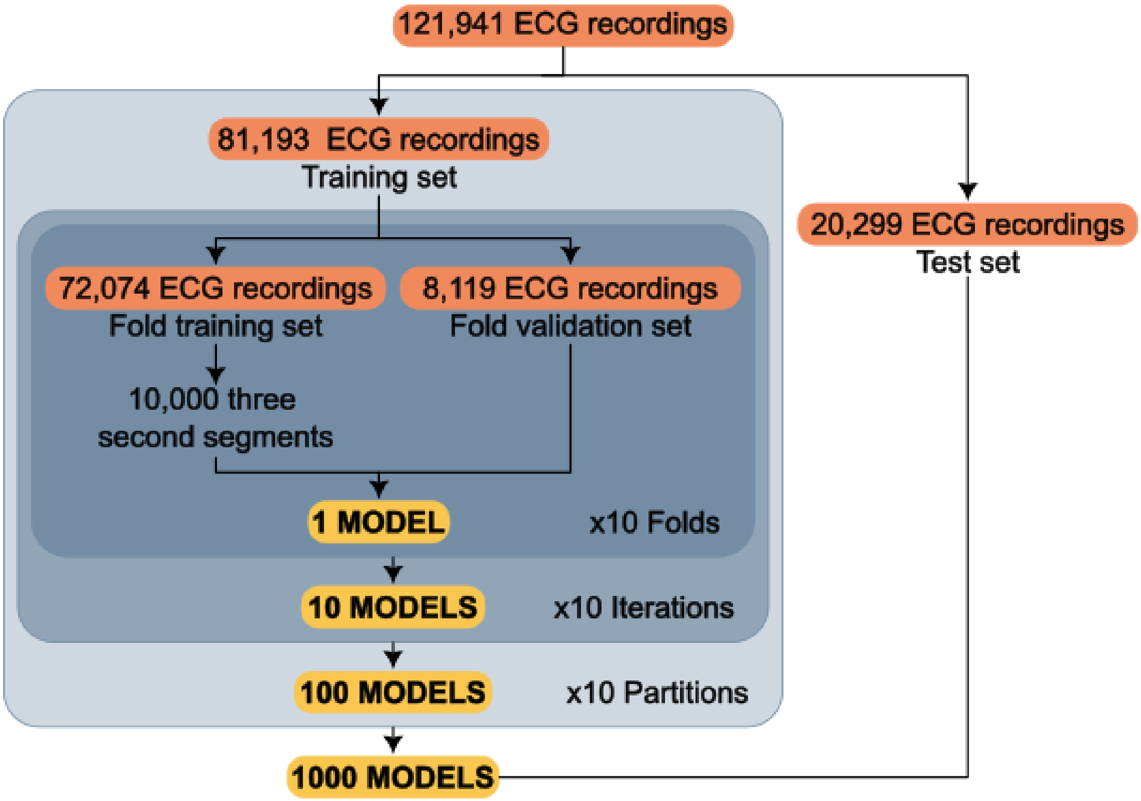


**Supplementary figure S2.** Ensembling strategy to generate 1000 distinct models. 10 distinct 10-fold partitions of the “training set” are generated, for each of those 100 models 10 sampling iterations are performed generating the 1000 unique models.

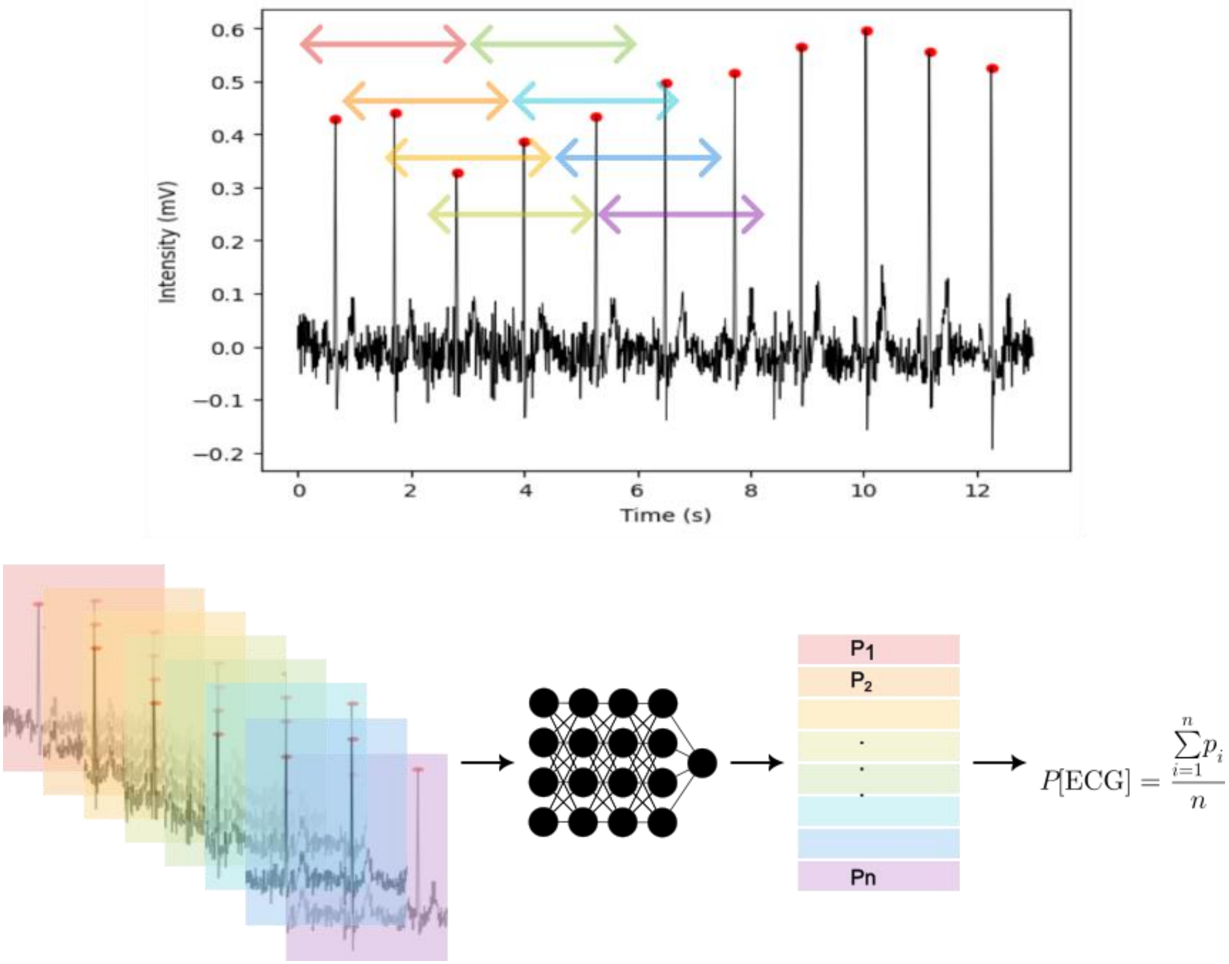


**Supplementary figure S3.** Generation of a single prediction vector by cropping full ECG recording into 3 second segments.

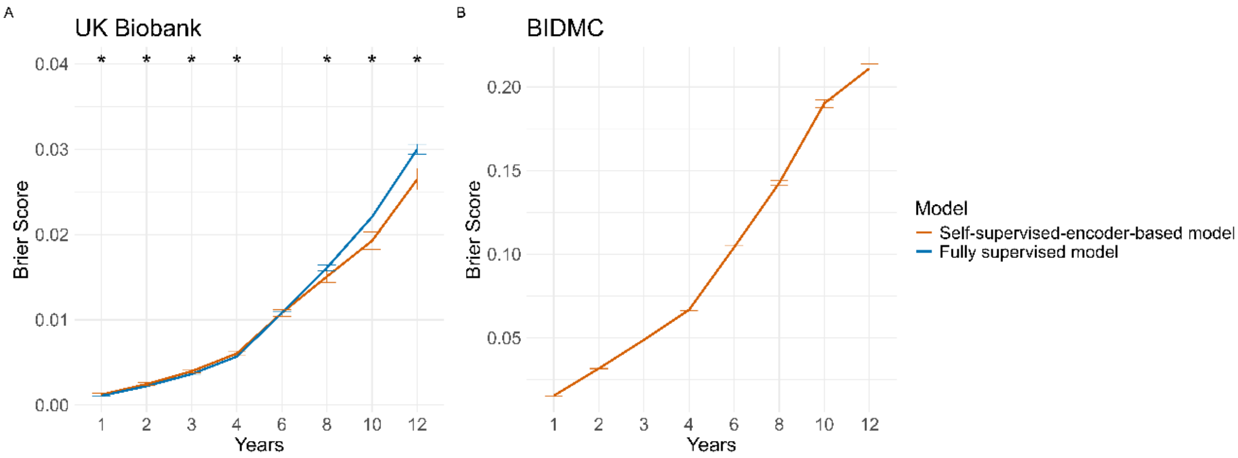

**Supplementary Figure S4.** Brier score. A) Performance comparison between self-supervised-encoder-based model and fully supervised model in UK Biobank. B) Performance of self-supervised-encoder-based model in the external validation set of BIDMC. Lines represent mean metric values; vertical lines denote 95% confidence intervals. Asterisks indicate statistical significance between models ($p < 0.05$). Orange lines represent the self-supervised-encoder-based model. Blue lines represent the fully supervised model.

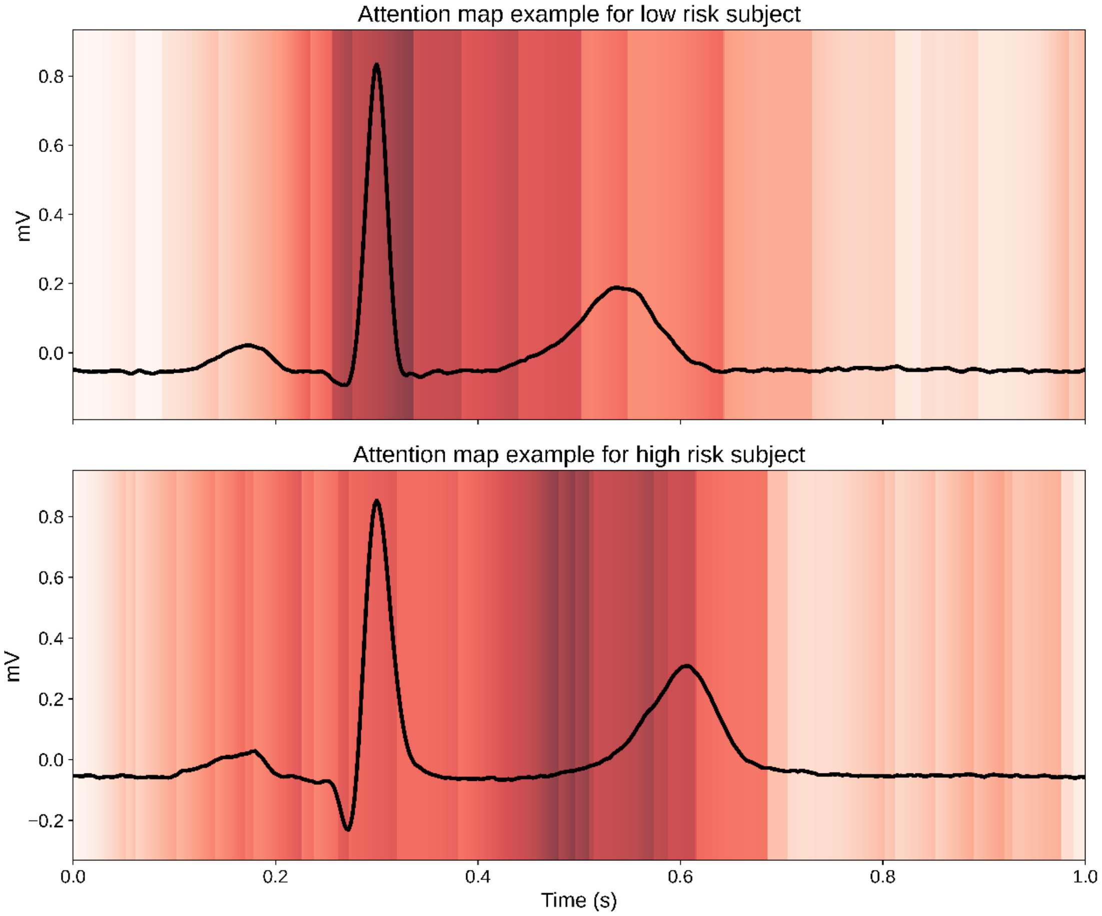



**Supplementary Figure S5.** Subject level attention maps generated from randomly selected subjects in the low-risk group (left) and the high-risk group (right).

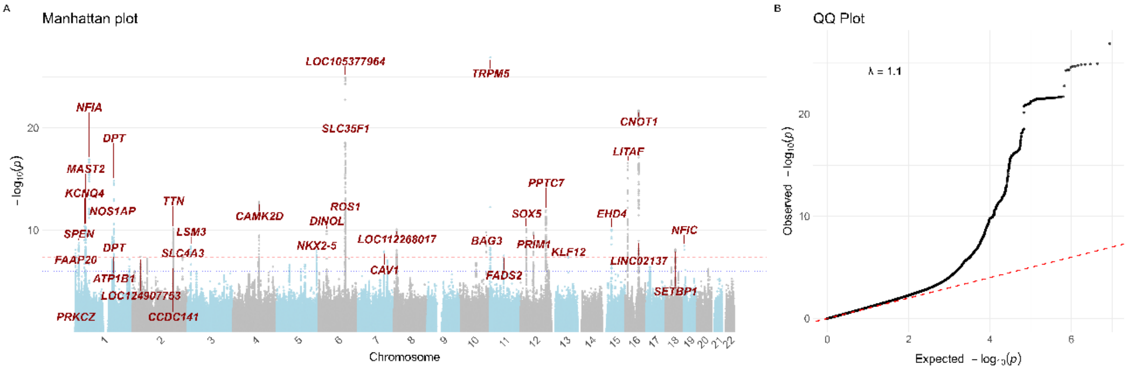


**Supplementary Figure S6.** Genome-wide association study results using the continuous the self-supervised-encoder-based AI-ECG model risk prediction from at 8 years as phenotype. A) Manhattan plot indicating the nearest gene to the Lead SNP B) QQ plot.

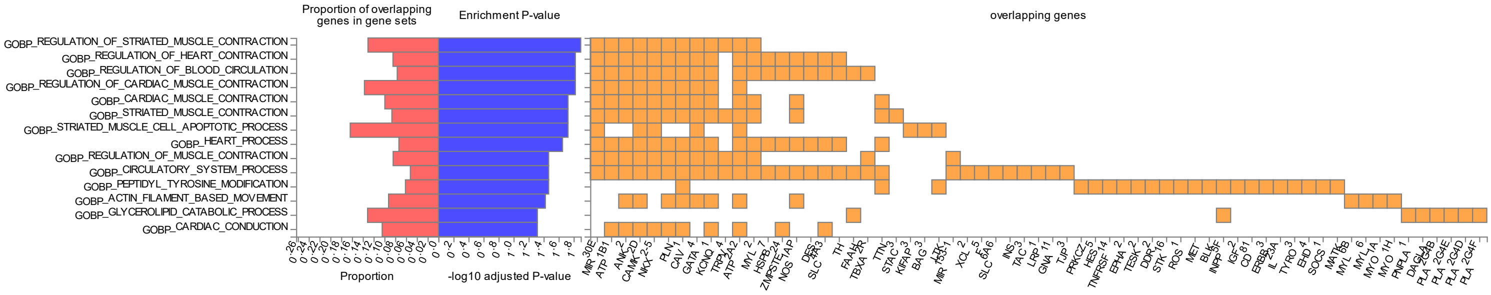


**Supplementary Figure S7**. Significantly enriched Gene-Ontology Biological-Processes terms extracted from the Functional Mapping and Annotation of Genome-Wide Association Studies (FUMA GWAS) online platform

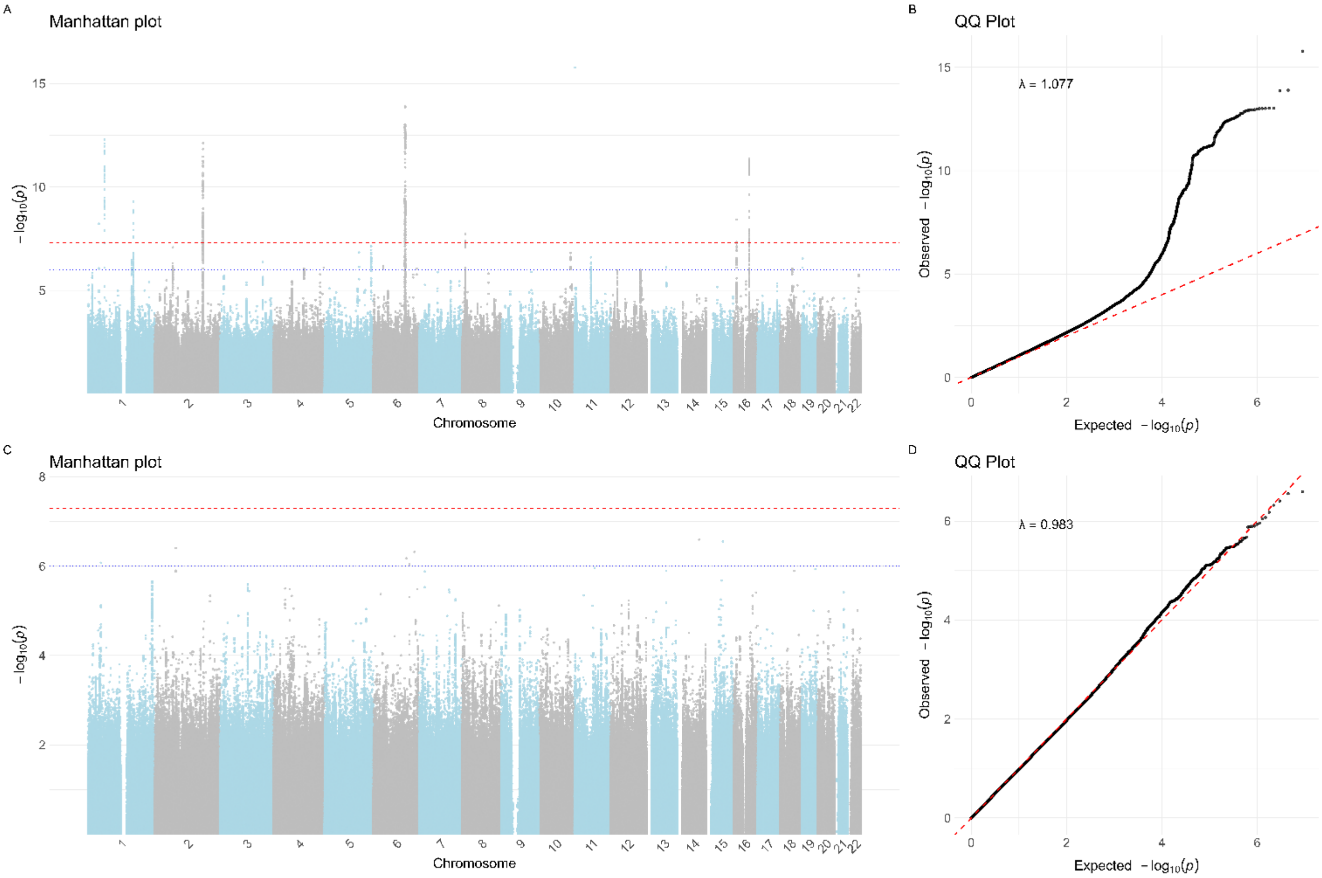


**Supplementary Figure S8**. Manhattan and QQ plots a) Manhattan plot non-censored, b) QQ plot non censored AI-ECG c) Manhattan plot binary d) QQ plot non-censored.

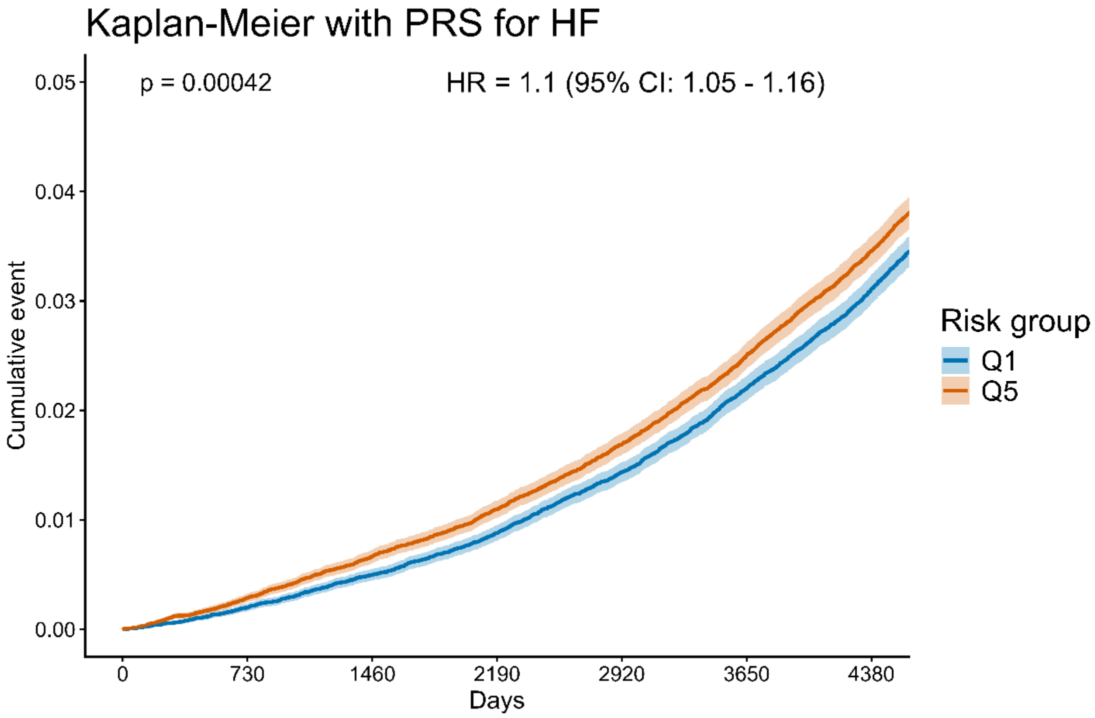


Number at risk

| Risk group | 0 | 730 | 1460 | 2190 | 2920 | 3650 | 4380 |
| --- | --- | --- | --- | --- | --- | --- | --- |
| Q1 | 67573 | 67075 | 66344 | 65432 | 64295 | 62896 | 60996 |
| Q5 | 67572 | 67052 | 66221 | 65254 | 64099 | 62716 | 60812 |

Days

**Supplementary Figure S9.** Kaplan-Meier survival curves and corresponding number at risk using the Polygenic Risk Score derived from the AI-ECG model HF risk prediction. Orange line represents the highest risk quintile. Blue line represents the lowest risk quintile.

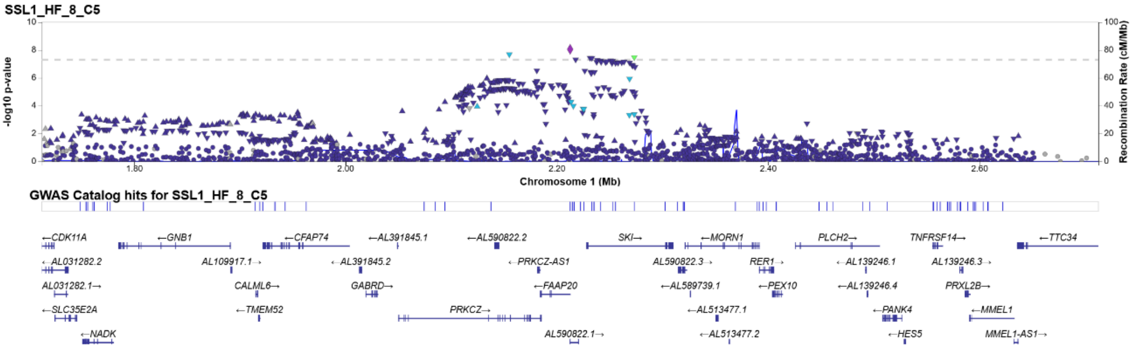


**Supplementary Figure S10.** Regional plot for loci rs2503715.

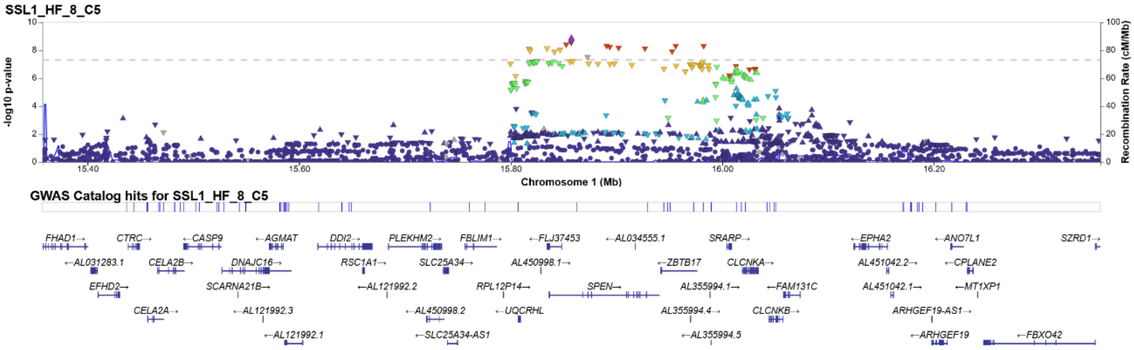


**Supplementary Figure S11.** Regional plot for loci rs61782193.

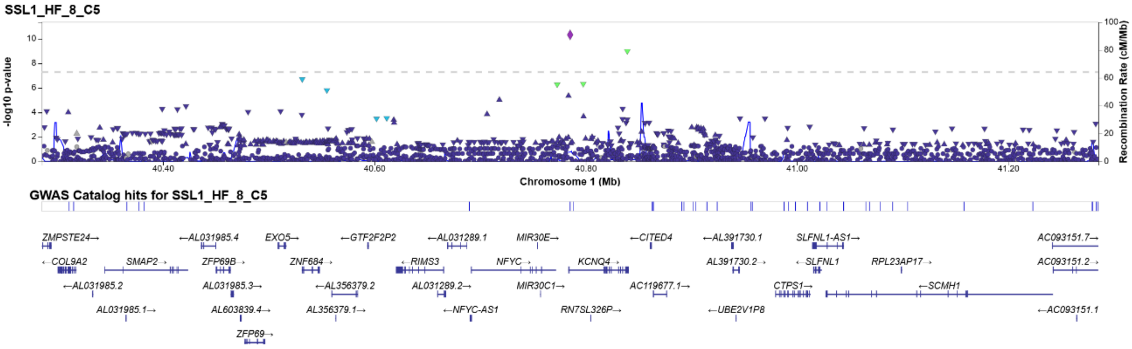


**Supplementary Figure S12.** Regional plot for loci rs116015634.

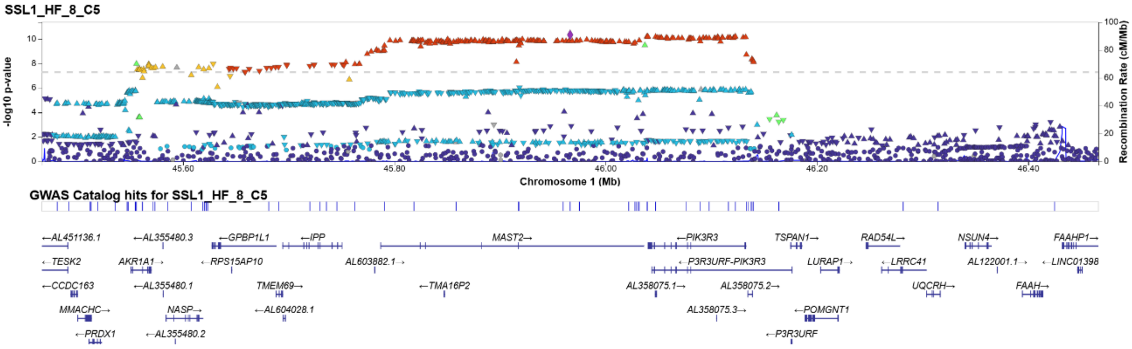


**Supplementary Figure S13.** Regional plot for loci rs7520050.

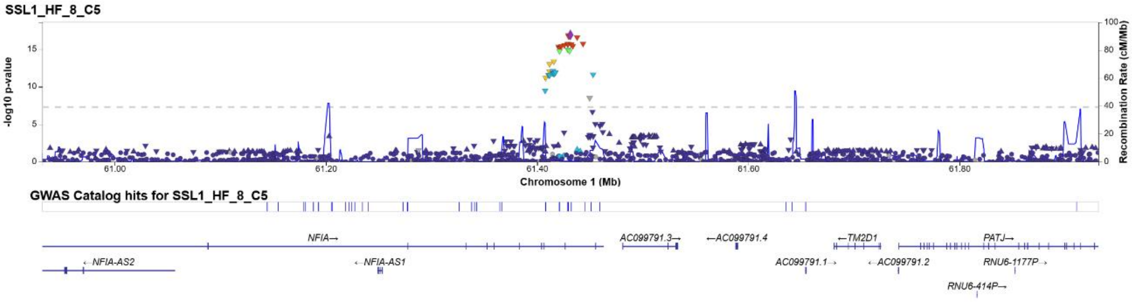


**Supplementary Figure S14.** Regional plot for loci rs4915741.

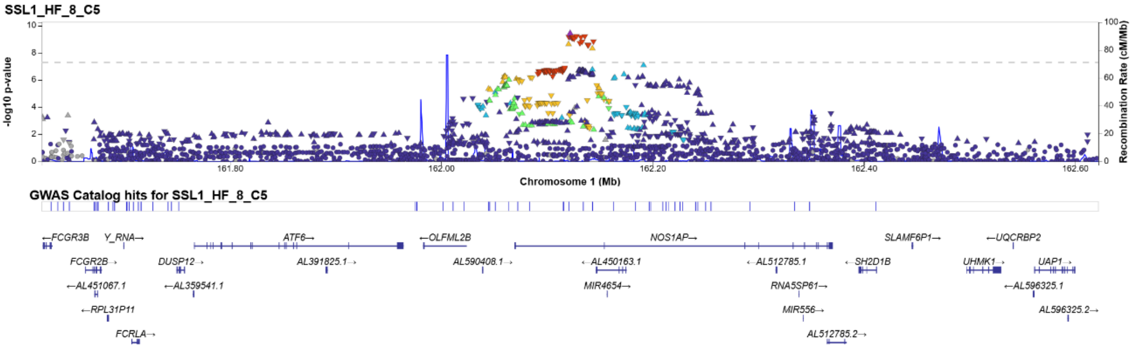


**Supplementary Figure S15.** Regional plot for loci rs16827674.

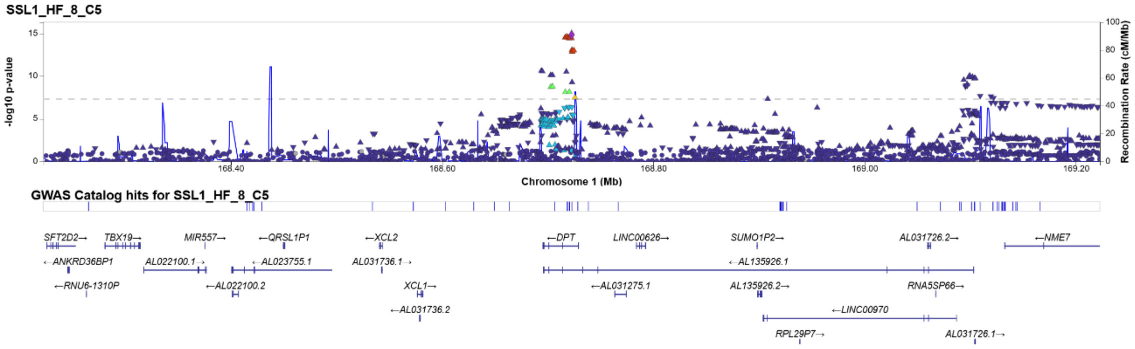


**Supplementary Figure S16.** Regional plot for loci rs678629.

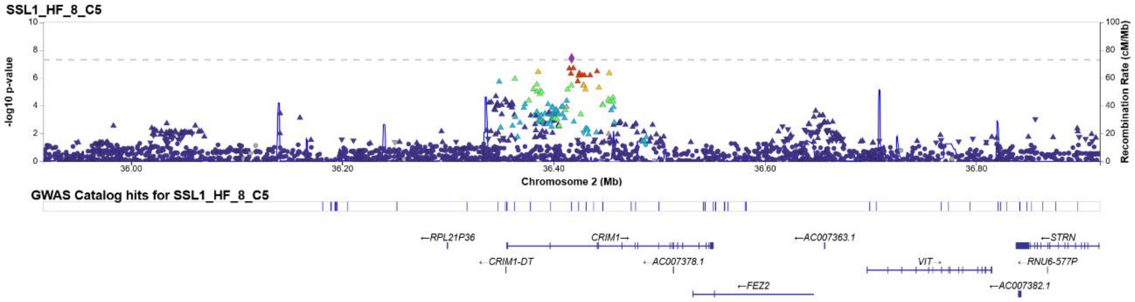


**Supplementary Figure S17.** Regional plot for loci rs3821160.

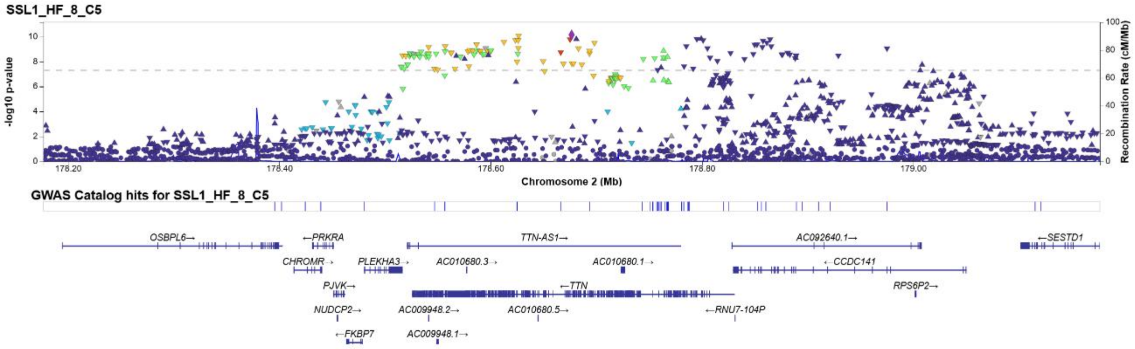


**Supplementary Figure S18.** Regional plot for loci rs71023451.

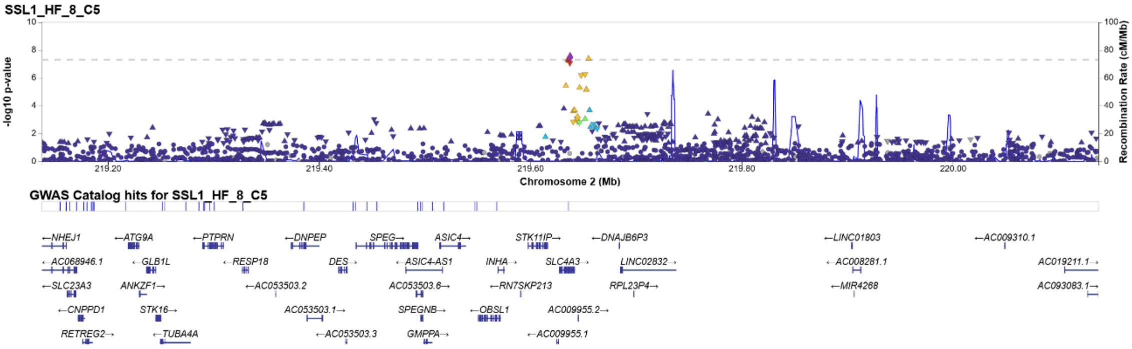


**Supplementary Figure S19.** Regional plot for loci rs635311.

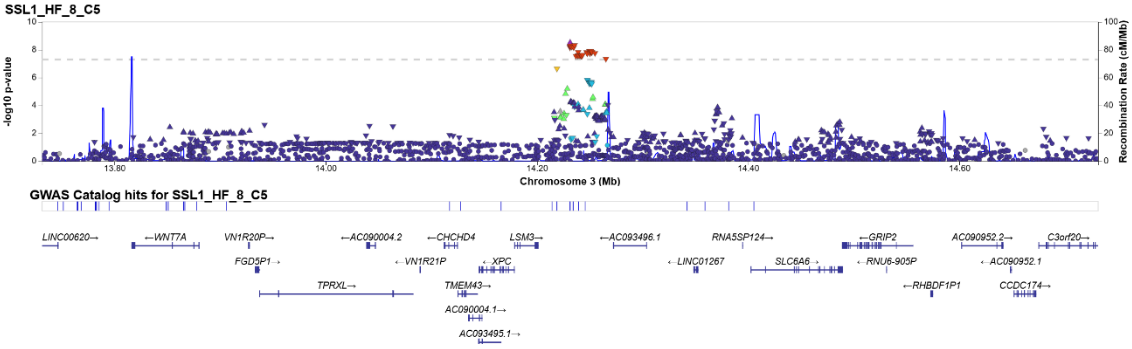


**Supplementary Figure S20.** Regional plot for loci rs4684185.

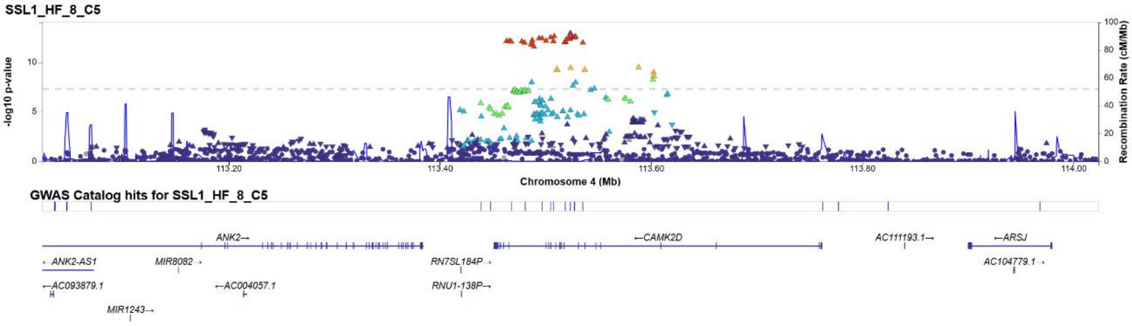


**Supplementary Figure S21.** Regional plot for loci rs6816233.

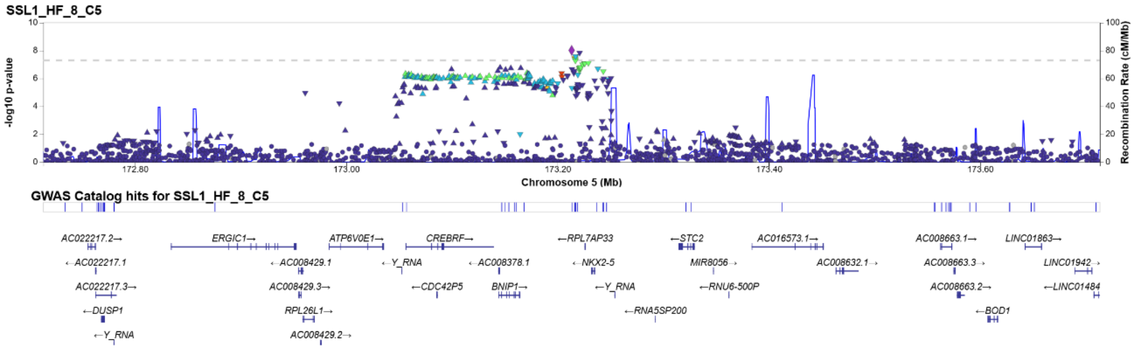


**Supplementary Figure S22.** Regional plot for loci rs55676951.

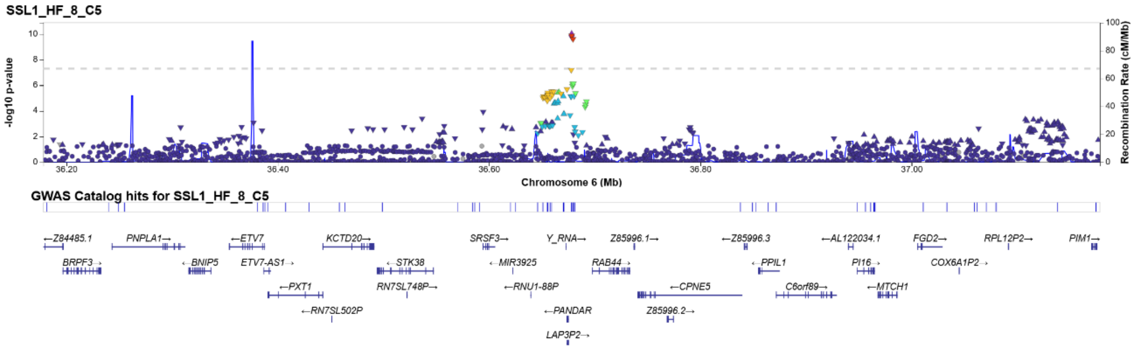


**Supplementary Figure S23.** Regional plot for loci rs730506.

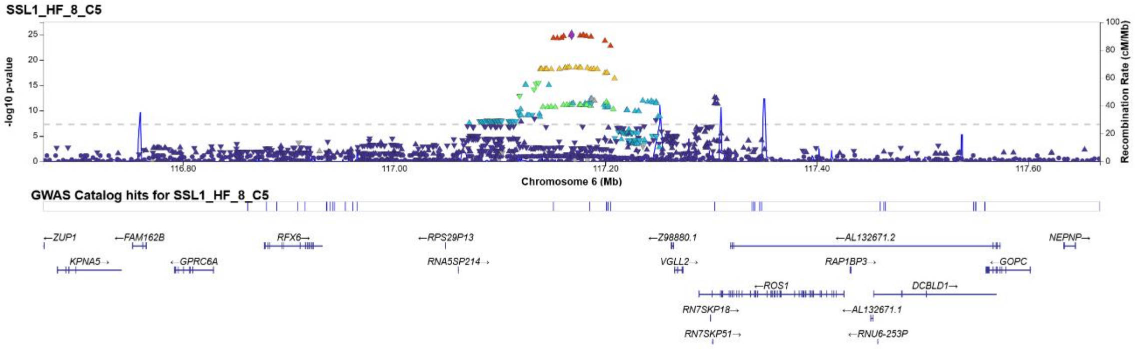


**Supplementary Figure S24.** Regional plot for loci rs1880782.

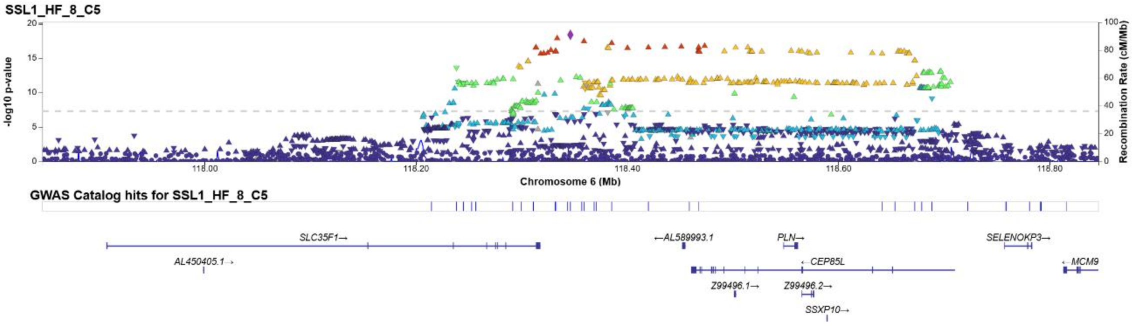


**Supplementary Figure S25.** Regional plot for loci rs11153730.

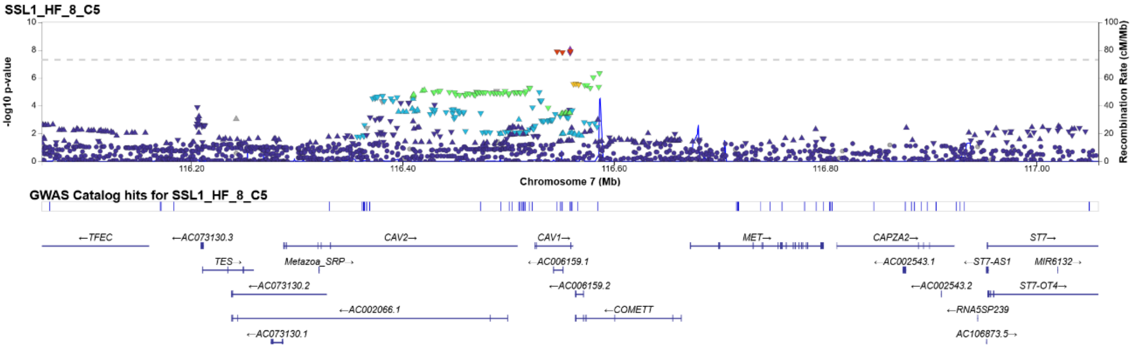


**Supplementary Figure S26.** Regional plot for loci rs1997571.

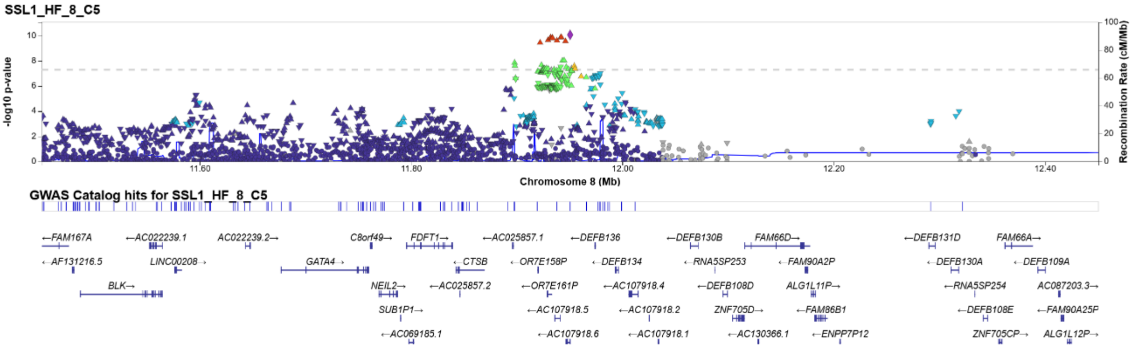


**Supplementary Figure S27.** Regional plot for loci rs73195040.

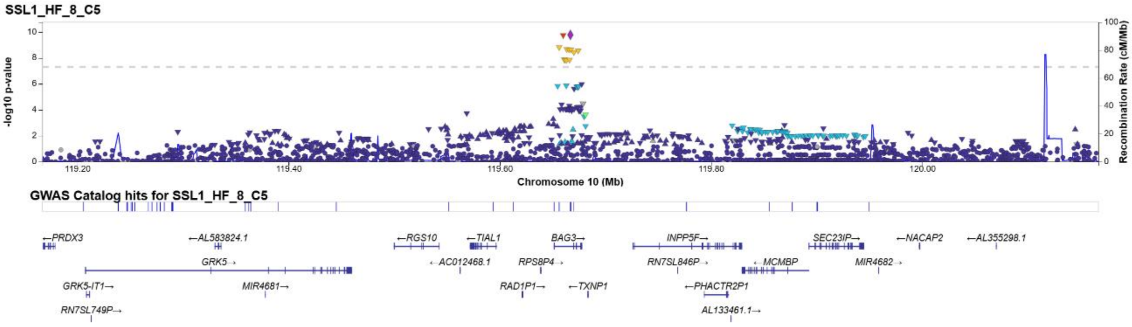


**Supplementary Figure S28.** Regional plot for loci rs7095308.

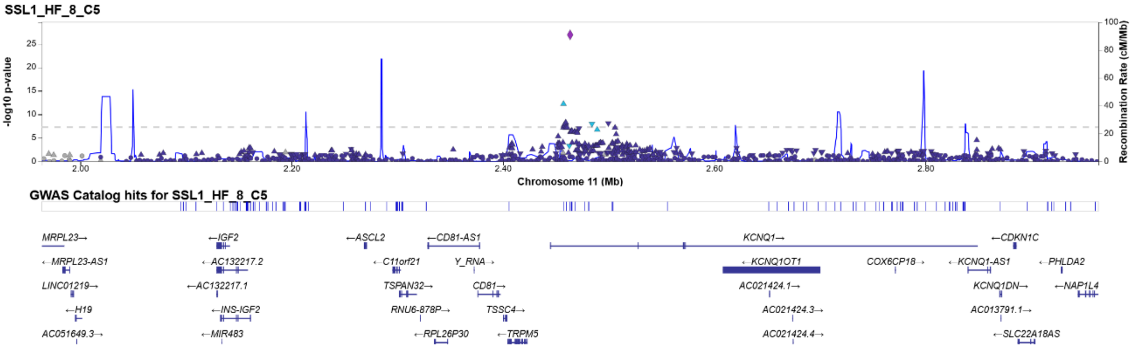


**Supplementary Figure S29.** Regional plot for loci rs2074238.

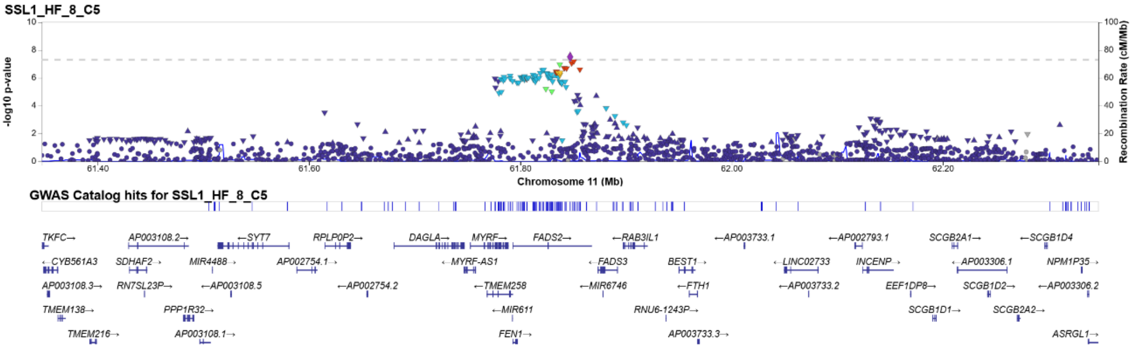


**Supplementary Figure S30.** Regional plot for loci rs2845572.

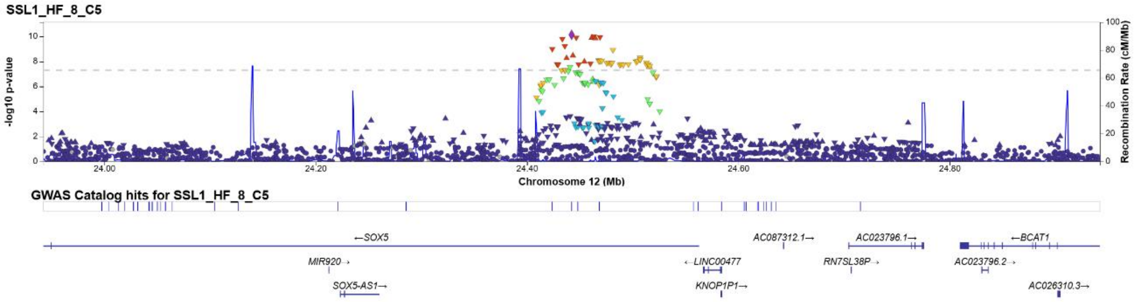


**Supplementary Figure S31.** Regional plot for loci rs7307613.

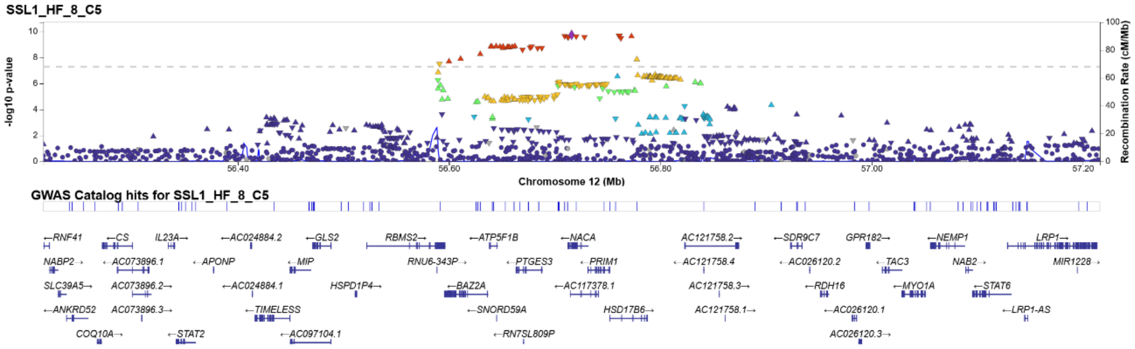


**Supplementary Figure S32.** Regional plot for loci rs2958149.

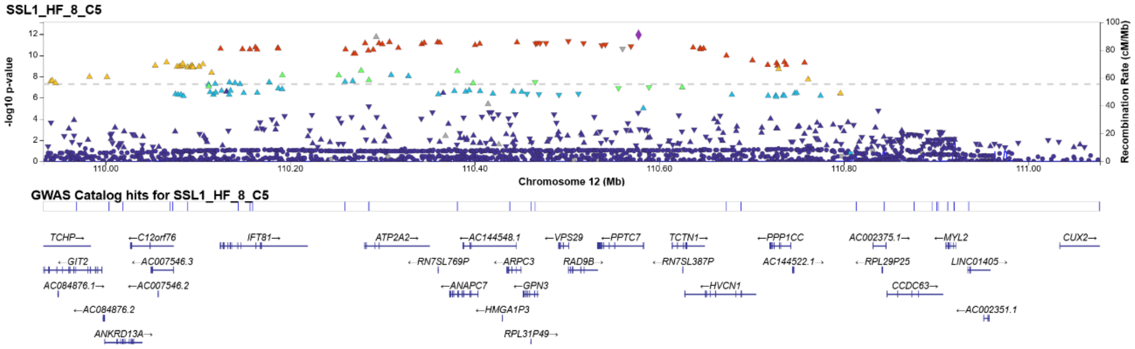


**Supplementary Figure S33.** Regional plot for loci rs113754228.

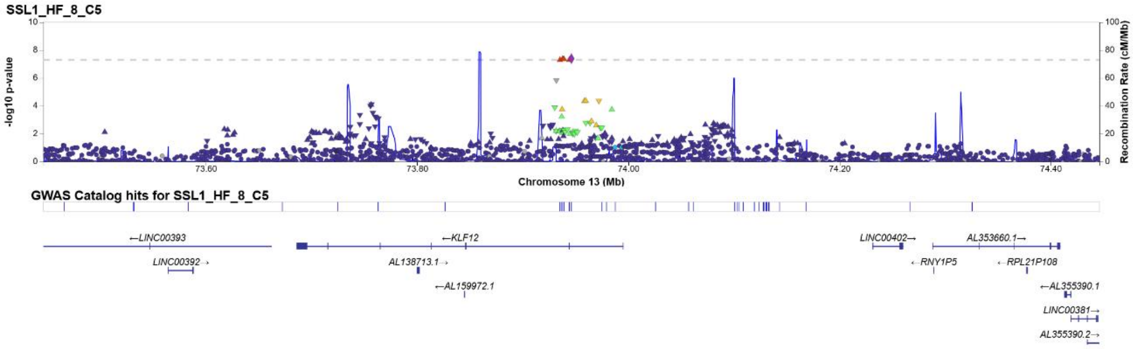


**Supplementary Figure S34.** Regional plot for loci rs1886512.

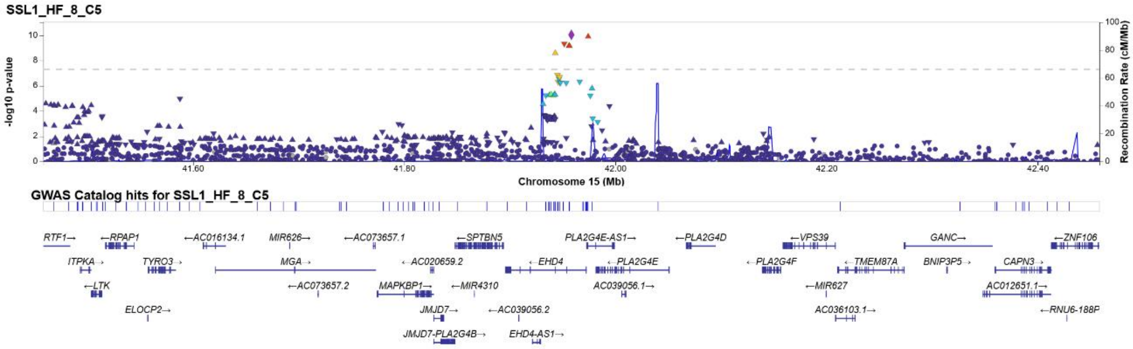


**Supplementary Figure S35.** Regional plot for loci rs1704407.

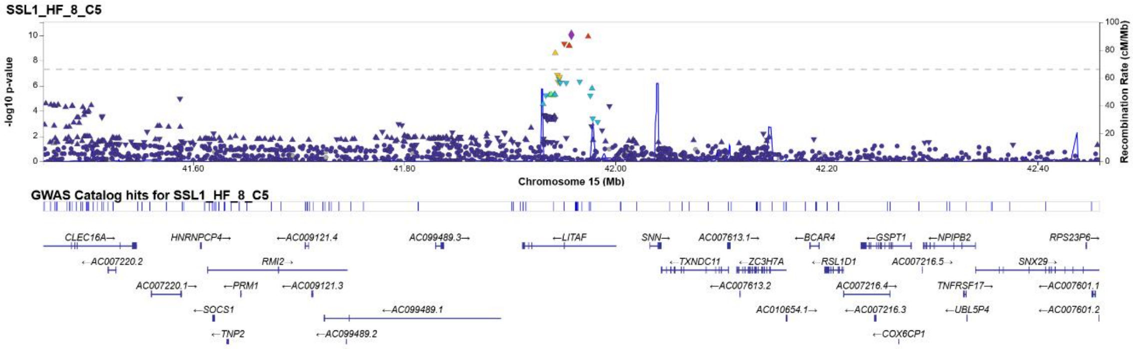


**Supplementary Figure S36.** Regional plot for loci rs7187498.

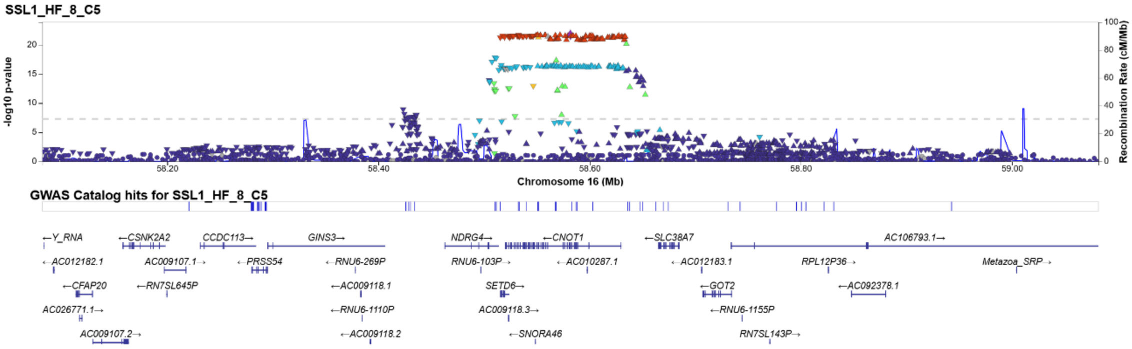


**Supplementary Figure S37.** Regional plot for loci rs9924805.

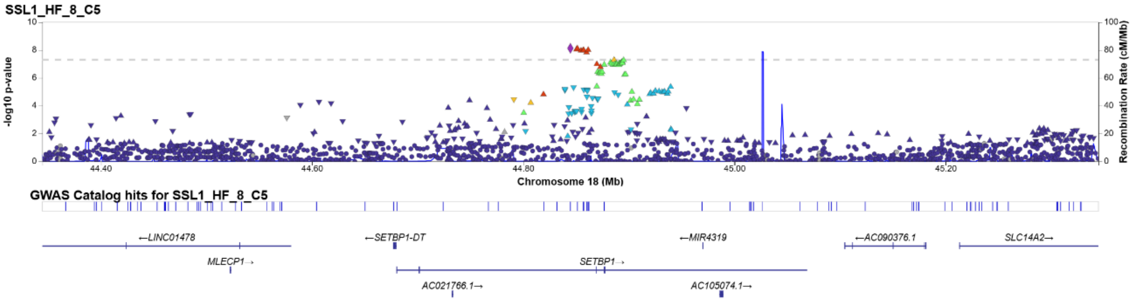


**Supplementary Figure S38.** Regional plot for loci rs1126225.

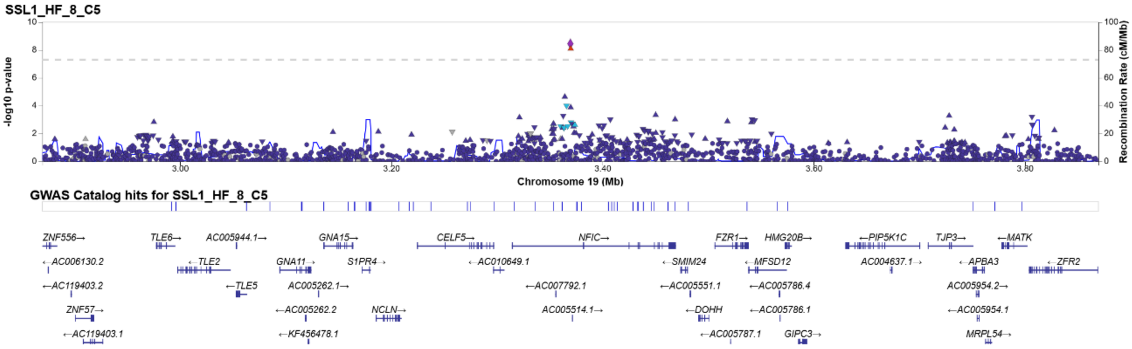


**Supplementary Figure S39.** Regional plot for loci rs11085015.

### Supplementary Tables

**Supplementary table S1.** Codes for heart failure definition. BIDMC used a broken-down list of the ICD9 and ICD10 codes. OPCS4, self-reported diagnostics and self-reported operations were only used in UK Biobank.

| Code | Type | Description |
| --- | --- | --- |
| I130 | ICD10 | Hypertensive heart and renal disease with both (congestive) heart failure |
| I132 | ICD10 | Hypertensive heart and renal disease with both (congestive) heart failure and renal failure |
| I50 | ICD10 | Heart failure |
| I500 | ICD10 | Congestive heart failure |
| I501 | ICD10 | Left ventricular failure |
| I509 | ICD10 | Heart failure, unspecified |
| 4280 | ICD9 | Congestive heart failure |
| 4281 | ICD9 | Left ventricular failure |
| 4289 | ICD9 | Heart failure, unspecified |
| K596 | OPCS4 | Implantation of cardioverter defibrillator using three electrode leads |
| K607 | OPCS4 | Implantation of intravenous biventricular cardiac pacemaker system |
| K617 | OPCS4 | Implantation of biventricular cardiac pacemaker system |
| 1076 | Self-reported diagnosis | heart failure/pulmonary odema |
| 1548 | Self-reported operation | pacemaker insertion |
| 1549 | Self-reported operation | pacemaker battery change |

**Supplementary table S2.** Databases used for self-supervised pre-training of the CPC model used as an encoder for feature extractor. In the database ICENTIA, ECG lead I-like was acquired from a wearable device. From MIMIC-IV-ECG only 713,875 lead I signals were used for pretraining.

| Database | Patients | Recordings | Leads | Fs (Hz) | Duration |
| --- | --- | --- | --- | --- | --- |
| ICENTIA | 11,000 | 542,157 | 1 | 250 | ~70 min |
| ECG-AR | 45,152 | 45,152 | 12 | 500 | 10 s |
| PTB-XL | 18,869 | 21,799 | 12 | 500 | 10 s |
| G12EC | 15,742 | 10,292 | 12 | 500 | 5 or 10 s |
| CPSC | 9,458 | 6,876 | 12 | 500 | 6 to 144 s |
| CPSC-Extra | 9,458 | 3,453 | 12 | 500 | 8 to 98 s |
| MIMIC-IV-ECG | 161,352 | 800,035 | 12 | 500 | 10 s |
| CODE-15% | 233,770 | 345,779 | 12 | 400 | 10.24 s |

**Supplementary table S3**. Study population used for AI-ECG model development and evaluation. Asterisk indicates a significant difference against the train set ($p < 0.05$). Follow up time is calculated from ECG recording date to diagnostic of HF or censoring date. SD: Standard deviation. p values were only calculated between UK biobank train and test sets.

| | UKBB | | BIDMC |
| --- | --- | --- | --- |
| | **Train set** | **Test set** | **External validation** |
| N | 81,193 | 20,299 | 122,728 |
| Female | 43,062 (53.04%) | 10,746 (52.94%) | 66,304 (54.03%) |
| Age (SD) | 59.73 (8.80) | 59.87 (8.83) | 55.37 (16.80) |
| BMI (SD) | 26.92 (4.49) | 26.91 (4.52) | - |
| Imaging visit | 28,786 (35.45%) | 7,244 (35.69%) | N/A |
| Follow up time (SD) | 9.56 (4.02) | 9.55 (4.02) | 7.29 (5.37) |
| HF 1 year | 86 (0.11%) | 22 (0.11%) | 1,876 (1.53%) |
| HF 2 years | 191 (0.24%) | 44 (0.22%) | 3,476 (2.83%) |
| HF 3 years | 279 (0.34%) | 72 (0.35%) | 4,898 (3.99%) |
| HF 4 years | 404 (0.50%) | 102 (0.50%) | 6,137 (5.00%) |
| HF 6 years | 641 (0.79%) | 165 (0.81%) | 8,263 (6.73%) |
| HF 8 years | 918 (1.13%) | 229 (1.13%) | 10,141 (8.26%) |
| HF 10 years | 1,276 (1.57%) | 294 (1.45%) | 11,657 (9.50%) |
| HF 12 years | 1,626 (2.00%) | 359 (1.77%)* | 12,961 (10.56 %) |

**Supplementary table S4.** Time dependent AUC-ROC evaluation of AI-ECG models. Values are reported with a 95% confidence interval calculated with a bootstrap with 1000 iterations. Asterisk indicates statistically significant difference ($p < 0.05$).

| Cohort | Year | Fully supervised model | Self-supervised-encoder-based model |
| --- | --- | --- | --- |
| **UK Biobank test set** | 1 | 0.796 (0.684 - 0.887) | 0.798 (0.687 - 0.889) |
| | 2 | 0.747 (0.669 - 0.818) | 0.805 (0.735 - 0.870) * |
| | 3 | 0.741 (0.680 - 0.798) | 0.787 (0.733 - 0.835) * |
| | 4 | 0.744 (0.697 - 0.795) | 0.787 (0.739 - 0.829) * |
| | 6 | 0.775 (0.737 - 0.815) | 0.828 (0.795 - 0.858) * |
| | 8 | 0.767 (0.731 - 0.801) | 0.828 (0.796 - 0.858) * |
| | 10 | 0.758 (0.725 - 0.788) | 0.812 (0.783 - 0.842) * |
| | 12 | 0.726 (0.697 - 0.756) | 0.789 (0.761 - 0.818) * |
| **BIDMC** | 1 | 0.725 (0.713 - 0.736) | 0.729 (0.718 - 0.740) * |
| | 2 | 0.711 (0.703 - 0.721) | 0.730 (0.722 - 0.739) * |
| | 3 | 0.706 (0.698 - 0.714) | 0.730 (0.724 - 0.738) * |
| | 4 | 0.705 (0.698 - 0.711) | 0.730 (0.723 - 0.736) * |
| | 6 | 0.700 (0.694 - 0.706) | 0.726 (0.720 - 0.732) * |
| | 8 | 0.694 (0.688 - 0.700) | 0.724 (0.719 - 0.730) * |
| | 10 | 0.691 (0.685 - 0.696) | 0.723 (0.718 - 0.728) * |
| | 12 | 0.691 (0.685 - 0.696) | 0.724 (0.718 - 0.729) * |

**Supplementary table S5.** Time dependent AP Score evaluation of AI-ECG models. Values are reported with a 95% confidence interval calculated with a bootstrap with 1000 iterations. Asterisk indicates statistically significant difference ($p < 0.05$).

| Cohort | Year | Fully supervised model | Self-supervised-encoder-based model |
|---|---|---|---|
| **UK Biobank test set** | 1 | 0.006 (0.003 - 0.012) | 0.007 (0.003 - 0.020) * |
| | 2 | 0.031 (0.006 - 0.081) | 0.024 (0.008 - 0.081) |
| | 3 | 0.026 (0.009 - 0.059) | 0.023 (0.011 - 0.060) |
| | 4 | 0.038 (0.017 - 0.070) | 0.035 (0.021 - 0.069) |
| | 6 | 0.072 (0.052 - 0.104) | 0.101 (0.074 - 0.143) * |
| | 8 | 0.114 (0.088 - 0.152) | 0.207 (0.159 - 0.265) * |
| | 10 | 0.129 (0.100 - 0.163) | 0.302 (0.244 - 0.358) * |
| | 12 | 0.136 (0.111 - 0.167) | 0.305 (0.260 - 0.356) * |
| **BIDMC** | 1 | 0.040 (0.037 - 0.043) | 0.040 (0.037 - 0.044) * |
| | 2 | 0.081 (0.077 - 0.086) | 0.082 (0.078 - 0.087) * |
| | 3 | 0.120 (0.115 - 0.126) | 0.130 (0.124 - 0.136) * |
| | 4 | 0.165 (0.160 - 0.172) | 0.177 (0.171 - 0.184) * |
| | 6 | 0.259 (0.252 - 0.267) | 0.278 (0.270 - 0.287) * |
| | 8 | 0.362 (0.355 - 0.370) | 0.390 (0.383 - 0.399) * |
| | 10 | 0.451 (0.443 - 0.458) | 0.490 (0.482 - 0.498) * |
| | 12 | 0.541 (0.534 - 0.548) | 0.579 (0.572 - 0.586) * |

**Supplementary table S6.** Time dependent average fold enrichment evaluation of AI-ECG models. Values are reported with a 95% confidence interval calculated with a bootstrap with 1000 iterations. Fold enrichment is defined as the AP score over the observed prevalence. Asterisk indicates statistically significant difference ($p < 0.05$).

| Cohort | Year | Fully supervised model | Self-supervised-encoder-based model |
| --- | --- | --- | --- |
| **UK Biobank test set** | 1 | 6.172 (2.750 - 11.377) | 8.252 (3.118 - 18.665) * |
| | 2 | 14.202 (2.588 - 36.248) | 13.554 (3.756 - 36.232) |
| | 3 | 7.411 (2.558 - 15.985) | 7.509 (3.099 - 16.187) |
| | 4 | 6.723 (2.960 - 12.152) | 6.773 (3.702 - 11.929) |
| | 6 | 6.582 (4.587 - 9.210) | 9.172 (6.551 - 12.697) * |
| | 8 | 6.736 (5.058 - 8.786) | 12.095 (9.155 - 15.274) * |
| | 10 | 5.390 (4.168 - 6.779) | 12.605 (10.170 - 14.915) * |
| | 12 | 4.193 (3.387 - 5.054) | 9.339 (7.919 - 10.860) * |
| **BIDMC** | 1 | 2.620 (2.440 - 2.815) | 2.609 (2.412 - 2.847) * |
| | 2 | 2.539 (2.401 - 2.687) | 2.572 (2.440 - 2.723) * |
| | 3 | 2.368 (2.270 - 2.474) | 2.556 (2.446 - 2.679) * |
| | 4 | 2.303 (2.223 - 2.391) | 2.459 (2.375 - 2.555) * |
| | 6 | 2.129 (2.070 - 2.191) | 2.285 (2.219 - 2.351) * |
| | 8 | 1.911 (1.870 - 1.954) | 2.060 (2.019 - 2.104) * |
| | 10 | 1.706 (1.678 - 1.734) | 1.855 (1.826 - 1.885) * |
| | 12 | 1.574 (1.553 - 1.593) | 1.683 (1.662 - 1.704) * |

**Supplementary table S7.** Time dependent Brier score evaluation of AI-ECG models. Values are reported with a 95% confidence interval calculated with a bootstrap with 1000 iterations. Asterisk indicates statistically significant difference ($p < 0.05$).

| Year | Fully supervised model UKB ($\times 10^{-3}$) | Self-supervised-encoder-based model UKB ($\times 10^{-3}$) | Self-supervised-encoder-based model BIDMC |
| --- | --- | --- | --- |
| 1 | 1.10 (1.08 - 1.13) | 1.23 (1.12 - 1.39) * | 0.154 (0.153 - 0.155) |
| 2 | 2.22 (2.14 - 2.27) | 2.46 (2.28 - 2.64) * | 0.032 (0.031 - 0.032) |
| 3 | 3.64 (3.53 - 3.71) | 3.97 (3.80 - 4.15) * | 0.049 (0.049 - 0.049) |
| 4 | 5.69 (5.57 - 5.80) | 6.05 (5.80 - 6.30) * | 0.067 (0.066 - 0.067) |
| 6 | 10.80 (10.56 - 10.99) | 10.81 (10.42 - 11.18) * | 0.104 (0.103 - 0.105) |
| 8 | 16.10 (15.74 - 16.42) | 15.08 (14.38 -15.80) * | 0.143 (0.141 - 0.144) |
| 10 | 22.07 (21.59 - 22.53) | 19.27 (18.27 - 20.39) * | 0.190 (0.188 - 0.192) |
| 12 | 30.00 (29.38 - 30.57) | 26.47 (25.22 - 27.65) * | 0.211 (0.208 - 0.214) |

**Supplementary table S8.** Polygenic Priority Score results from the 36 independent signals identified by the GWAS on the AI-ECG HF prediction.

| Genomic position | rsID | P | Score | Symbol |
| --- | --- | --- | --- | --- |
| **PRIMARY SIGNALS** | | | | |
| 1:2212668 | rs2503715 | 8.867E-09 | 0.862 | *SKI* |
| 1:15857317 | rs61782193 | 1.775E-09 | 0.591 | *HSPB7* |
| 1:40785289 | rs116015634 | 4.565E-11 | 0.407 | *KCNQ4* |
| 1:45966433 | rs7520050 | 4.384E-11 | 0.499 | *MAST2* |
| 1:61431476 | rs4915741 | 1.198E-17 | 1.171 | *NFIA* |
| 1:162122046 | rs16827674 | 4.711E-10 | 0.991 | *NOS1AP* |
| 1:168722662 | rs678629 | 1.473E-15 | 0.769 | *NME7* |
| 2:36417085 | rs3821160 | 3.970E-08 | 0.950 | *CRIM1* |
| 2:178676675 | rs71023451 | 7.005E-11 | 2.714 | *TTN* |
| 2:219637645 | rs635311 | 3.313E-08 | 0.535 | *TUBA4A* |
| 3:14231414 | rs4684185 | 4.027E-09 | 0.094 | *WNT7A* |
| 4:113523590 | rs6816233 | 1.757E-13 | 1.811 | *CAMK2D* |
| 5:173213277 | rs55676951 | 9.563E-09 | 1.666 | *NKX2-5* |
| 6:36678191 | rs730506 | 1.262E-10 | 0.665 | *CDKN1A* |
| 6:117168041 | rs1880782 | 1.130E-25 | 0.643 | *VGLL2* |
| 6:118346359 | rs11153730 | 4.091E-19 | 2.518 | *PLN* |
| 7:116558567 | rs1997571 | 1.190E-08 | 3.353 | *CAV1* |
| 8:11950572 | rs73195040 | 8.410E-11 | 1.554 | *GATA4* |
| 10:119666800 | rs7095308 | 1.664E-10 | 2.018 | *BAG3* |
| 11:2463573 | rs2074238 | 1.250E-27 | 1.516 | *KCNQ1* |
| 11:61847123 | rs2845572 | 3.129E-08 | 0.217 | *CPSF7* |
| 12:24442258 | rs7307613 | 7.305E-11 | 0.219 | *SOX5* |
| 12:56716008 | rs2958149 | 1.778E-10 | 0.685 | *NAB2* |
| 12:110577718 | rs113754228 | 1.158E-12 | 0.846 | *ATP2A2* |
| 13:73946049 | rs1886512 | 4.098E-08 | 0.368 | *KLF12* |
| 15:41958353 | rs1704407 | 9.164E-11 | 0.790 | *EHD4* |
| 16:11594023 | rs7187498 | 2.638E-17 | 0.796 | *LITAF* |
| 16:58581755 | rs9924805 | 1.909E-22 | 0.958 | *CNOT1* |
| 18:44844629 | rs1126225 | 7.486E-09 | 0.480 | *SETBP1* |
| 19:3369574 | rs11085015 | 3.560E-09 | 0.607 | *NFIC* |
| **SECONDARY SIGNALS** | | | | |
| 1:2181138 | rs262692 | 2.995E-07 | 0.862 | *SKI* |
| 1:169096038 | rs1200119 | 1.153E-09 | 0.769 | *NME7* |
| 1:169119441 | rs2143290 | 2.261E-08 | 0.769 | *NME7* |
| 2:178901321 | rs7602042 | 3.021E-07 | 2.714 | *TTN* |
| 6:117303435 | rs210966 | 2.346E-13 | 0.643 | *VGLL2* |
| 16:58423423 | rs7186158 | 1.125E-09 | 0.958 | *CNOT1* |

**Supplementary table S9.** eQTL-Colocalisation results from the 36 independent signals identified by the GWAS on the AI-ECG HF prediction.

| SNV | $R^2$ | Proxy | Symbol | Tissue | PPH4 |
| --- | --- | --- | --- | --- | --- |
| 1:15857317:A_G | 0.875 | 1:15818360:C_G | *ENSG00000178715* | Artery_Aorta | 0.447 |
| 1:169119441:C_T | 1.000 | 1:169119441:C_T | *ATP1B1* | Heart_Atrial_Appendage | 0.000 |
| 1:45966433:A_C | 0.928 | 1:45894382:C_T | *MAST2* | Heart_Left_Ventricle | 0.350 |
| 1:45966433:A_C | 0.928 | 1:45823174:C_G | *MAST2* | Heart_Atrial_Appendage | 0.347 |
| 1:45966433:A_C | 0.928 | 1:45823174:C_G | *MAST2* | Artery_Tibial | 0.345 |
| 1:45966433:A_C | 0.923 | 1:45801260:C_T | *MAST2* | Artery_Aorta | 0.343 |
| 1:45966433:A_C | 0.937 | 1:45889407:A_G | *MAST2* | Artery_Coronary | 0.325 |
| 1:45966433:A_C | 0.927 | 1:45824960:A_T | *TMEM69* | Artery_Aorta | 0.323 |
| 2:219637645:A_C | 1.000 | 2:219637645:A_C | *ENSG00000267919* | Heart_Left_Ventricle | 0.976 |
| 3:14231414:C_T | 0.947 | 3:14247058:C_T | *LINC01267* | Heart_Atrial_Appendage | 0.670 |
| 4:113523590:A_T | 0.917 | 4:113527500:A_G | *CAMK2D* | Heart_Atrial_Appendage | 0.691 |
| 6:117168041:G_T | 0.973 | 6:117204822:C_G | *VGLL2* | Heart_Atrial_Appendage | 0.890 |
| 6:117168041:G_T | 0.975 | 6:117150788:A_G | *FAM162B* | Artery_Coronary | 0.192 |
| 6:118346359:C_T | 0.824 | 6:118321105:A_ACT | *ENSG00000230202* | Heart_Left_Ventricle | 0.074 |
| 11:2463573:C_T | 1.000 | 11:2463573:C_T | *KCNQ1* | Heart_Atrial_Appendage | 0.984 |
| 12:110577718:T_TTAAC | 0.814 | 12:110737752:A_C | *ENSG00000278993* | Artery_Tibial | 0.329 |
| 12:24442258:C_T | 0.822 | 12:24448884:C_T | *SOX5* | Heart_Left_Ventricle | 0.768 |
| 13:73946049:A_T | 0.815 | 13:73935209:A_G | *KLF12* | Heart_Atrial_Appendage | 0.957 |
| 16:11594023:A_T | 1.000 | 16:11594023:A_T | *LITAF* | Artery_Aorta | 0.976 |
| 16:58581755:C_T | 0.958 | 16:58627552:C_T | *NDRG4* | Heart_Left_Ventricle | 0.463 |

**Supplementary table S10.** Missense variant identified by Variant Effect Predictor from the 36 independent signals identified by the GWAS on the AI-ECG HF prediction.

| Genomic position | rsID | Proxy | $R^2$ | Symbol | Polyphen | SIFT |
|---|---|---|---|---|---|---|
| 1:45966433 | rs7520050 | rs1707336 | 0.945 | *MAST2* | possibly_damaging (0.461) | deleterious_low_confidence (0) |
| 1:45966433 | rs7520050 | rs1707336 | 0.945 | *MAST2* | benign (0.046) | deleterious_low_confidence (0) |
| 1:45966433 | rs7520050 | rs1707336 | 0.945 | *MAST2* | benign (0.209) | deleterious_low_confidence (0) |
| 1:45966433 | rs7520050 | rs1707336 | 0.945 | *MAST2* | | deleterious_low_confidence |
| 1:45966433 | rs7520050 | rs1707336 | 0.945 | *MAST2* | benign (0.028) | deleterious_low_confidence (0) |
| 12:56716008 | rs2958149 | | | *NACA* | benign (0.184) | deleterious (0) |
| 12:56716008 | rs2958149 | | | *NACA* | benign (0.001) | tolerated (1) |
| 12:56716008 | rs2958149 | | | *NACA* | benign (0.271) | deleterious (0) |
| 12:56716008 | rs2958149 | | | *NACA* | benign (0.003) | deleterious_low_confidence (0) |
| 12:56716008 | rs2958149 | | | *NACA* | benign (0) | tolerated_low_confidence (1) |
| 12:56716008 | rs2958149 | | | *NACA* | benign (0) | deleterious_low_confidence (0.01) |
| 12:56716008 | rs2958149 | rs2926743 | 0.996 | *NACA* | unknown (0) | deleterious (0) |
| 12:56716008 | rs2958149 | rs2926743 | 0.996 | *NACA* | unknown (0) | tolerated (1) |
| 12:56716008 | rs2958149 | rs2926743 | 0.996 | *NACA* | unknown (0) | tolerated (0.1) |
| 12:56716008 | rs2958149 | rs2926743 | 0.996 | *NACA* | unknown (0) | deleterious_low_confidence (0) |
| 12:56716008 | rs2958149 | rs2926743 | 0.996 | *NACA* | unknown (0) | tolerated_low_confidence (1) |
| 12:56716008 | rs2958149 | rs2926743 | 0.996 | *NACA* | unknown (0) | tolerated_low_confidence (0.1) |
| 2:219637645 | rs635311 | | | *SLC4A3* | benign (0) | tolerated_low_confidence (0.2) |
| 2:219637645 | rs635311 | | | *SLC4A3* | benign (0) | tolerated_low_confidence (0.11) |
| 2:219637645 | rs635311 | | | *SLC4A3* | | |
| 2:219637645 | rs635311 | rs684428 | 0.804 | *SLC4A3* | benign (0.057) | deleterious_low_confidence (0.01) |
| 2:219637645 | rs635311 | rs684428 | 0.804 | *SLC4A3* | benign (0.019) | tolerated_low_confidence (0.05) |
| 2:219637645 | rs635311 | rs684428 | 0.804 | *SLC4A3* | benign (0.063) | deleterious_low_confidence (0.01) |
| 2:219637645 | rs635311 | rs684428 | 0.804 | *SLC4A3* | benign (0.021) | tolerated_low_confidence (0.05) |

**Supplementary table S11.** HI-C results from the 36 independent signals identified by the GWAS on the AI-ECG HF prediction.

| Loci | Genomic position | rsID | $R^2$ | Proxy | Symbol | Tissue | rsID proxy | Ranking | Probability Score |
|---|---|---|---|---|---|---|---|---|---|
| 2 | 1:15857317 | rs61782193 | 0.849 | 1:15804617 | *C1orf64* | Aorta | rs4661338 | 1b | 0.351 |
| 2 | 1:15857317 | rs61782193 | 0.888 | 1:15817284 | *CLCNKB* | Aorta | rs1976402 | 1f | 0.554 |
| 2 | 1:15857317 | rs61782193 | 0.875 | 1:15818360 | *CLCNKB* | Aorta | rs6674071 | 1f | 0.554 |
| 2 | 1:15857317 | rs61782193 | 0.961 | 1:15952546 | *FBLIM1* | Aorta | rs9660676 | 1b | 0.643 |
| 2 | 1:15857317 | rs61782193 | 0.964 | 1:15955931 | *FBLIM1* | Aorta | rs2179615 | 1f | 0.554 |
| 4 | 1:45966433 | rs7520050 | 0.92 | 1:45805380 | *AKR1A1* | Aorta | rs12411269 | 1b | 0.282 |
| 4 | 1:45966433 | rs7520050 | 0.923 | 1:45819789 | *AKR1A1* | Left Ventricle | rs6695809 | 1f | 0.553 |
| 4 | 1:45966433 | rs7520050 | 0.923 | 1:45819789 | *MAST2* | Aorta | rs6695809 | 1f | 0.553 |
| 4 | 1:45966433 | rs7520050 | 0.917 | 1:45822197 | *AKR1A1* | Left Ventricle | rs11211199 | 1f | 0.223 |
| 4 | 1:45966433 | rs7520050 | 0.917 | 1:45822197 | *MAST2* | Aorta | rs11211199 | 1f | 0.223 |
| 4 | 1:45966433 | rs7520050 | 0.928 | 1:45823174 | *AKR1A1* | Left Ventricle | rs4376778 | 1f | 0.553 |
| 4 | 1:45966433 | rs7520050 | 0.928 | 1:45823174 | *MAST2* | Aorta | rs4376778 | 1f | 0.553 |
| 4 | 1:45966433 | rs7520050 | 0.915 | 1:45823744 | *MAST2* | Aorta | rs6694340 | 1f | 0.553 |
| 4 | 1:45966433 | rs7520050 | 0.915 | 1:45823744 | *AKR1A1* | Left Ventricle | rs6694340 | 1f | 0.553 |
| 4 | 1:45966433 | rs7520050 | 0.923 | 1:45824916 | *AKR1A1* | Left Ventricle | rs6672898 | 1f | 0.553 |
| 4 | 1:45966433 | rs7520050 | 0.923 | 1:45824916 | *MAST2* | Aorta | rs6672898 | 1f | 0.553 |
| 4 | 1:45966433 | rs7520050 | 0.927 | 1:45824960 | *AKR1A1* | Left Ventricle | rs6661910 | 1f | 0.469 |
| 4 | 1:45966433 | rs7520050 | 0.927 | 1:45824960 | *MAST2* | Aorta | rs6661910 | 1f | 0.469 |
| 4 | 1:45966433 | rs7520050 | 0.936 | 1:45864212 | *AKR1A1* | Aorta | rs6688365 | 1f | 0.554 |
| 4 | 1:45966433 | rs7520050 | 0.939 | 1:45888838 | *UQCRH, LRRC41* | Aorta | rs6668284 | 1f | 0.553 |
| 4 | 1:45966433 | rs7520050 | 0.937 | 1:45889407 | *UQCRH, LRRC41* | Aorta | rs7515491 | 1f | 0.398 |
| 4 | 1:45966433 | rs7520050 | 0.945 | 1:45893159 | *UQCRH, LRRC41* | Aorta | rs12409773 | 1f | 0.554 |
| 4 | 1:45966433 | rs7520050 | 0.947 | 1:45893210 | *UQCRH, LRRC41* | Aorta | rs12410070 | 2b | 0.649 |
| 4 | 1:45966433 | rs7520050 | 0.945 | 1:45893214 | *UQCRH, LRRC41* | Aorta | rs12410071 | 2b | 0.657 |
| 4 | 1:45966433 | rs7520050 | 0.924 | 1:46039049 | *TSPAN1, PIK3R3* | Aorta | rs11211251 | 1f | 0.554 |
| 4 | 1:45966433 | rs7520050 | 0.924 | 1:46039049 | *LURAP1* | Aorta | rs11211251 | 1f | 0.554 |
| 4 | 1:45966433 | rs7520050 | 0.876 | 1:46039637 | *TSPAN1, PIK3R3* | Aorta | rs1707321 | 1f | 0.554 |
| 4 | 1:45966433 | rs7520050 | 0.876 | 1:46039637 | *LURAP1* | Aorta | rs1707321 | 1f | 0.554 |
| 4 | 1:45966433 | rs7520050 | 0.878 | 1:46049270 | *TSPAN1, PIK3R3* | Left Ventricle | rs1707340 | 1f | 0.223 |
| 4 | 1:45966433 | rs7520050 | 0.878 | 1:46051191 | *TSPAN1, PIK3R3* | Left Ventricle | rs785473 | 1f | 0.553 |
| 4 | 1:45966433 | rs7520050 | 0.872 | 1:46062927 | *LURAP1* | Right Ventricle | rs1768816 | 1f | 0.554 |
| 4 | 1:45966433 | rs7520050 | 0.872 | 1:46062927 | *TSPAN1, PIK3R3* | Left Ventricle | rs1768816 | 1f | 0.554 |
| 4 | 1:45966433 | rs7520050 | 0.872 | 1:46064168 | *LURAP1* | Right Ventricle | rs11211252 | 1f | 0.553 |
| 4 | 1:45966433 | rs7520050 | 0.872 | 1:46064168 | *TSPAN1, PIK3R3* | Left Ventricle | rs11211252 | 1f | 0.553 |
| 4 | 1:45966433 | rs7520050 | 0.826 | 1:46120954 | *LURAP1* | Aorta | rs785494 | 1f | 0.120 |
| 4 | 1:45966433 | rs7520050 | 0.805 | 1:46139697 | *TSPAN1, PIK3R3* | Aorta | rs2486445 | 1f | 0.554 |
| 4 | 1:45966433 | rs7520050 | 0.805 | 1:46139697 | *LURAP1* | Aorta | rs2486445 | 1f | 0.554 |
| 4 | 1:45966433 | rs7520050 | 0.805 | 1:46139697 | *NSUN4* | Aorta | rs2486445 | 1f | 0.554 |
| 8 | 2:36417085 | rs3821160 | 0.905 | 2:36414883 | *CRIM1* | Aorta | rs10184816 | 1f | 0.554 |
| 8 | 2:36417085 | rs3821160 | 0.991 | 2:36416455 | *CRIM1* | Aorta | rs918051 | 1f | 0.554 |
| 8 | 2:36417085 | rs3821160 | 0.829 | 2:36422869 | *CRIM1* | Aorta | rs3770901 | 1b | 0.958 |
| 8 | 2:36417085 | rs3821160 | 0.822 | 2:36423735 | *CRIM1* | Aorta | rs4670556 | 1f | 0.223 |
| 8 | 2:36417085 | rs3821160 | 0.812 | 2:36424418 | *CRIM1* | Aorta | rs4670146 | 1f | 0.553 |
| 13 | 5:173213277 | rs55676951 | | | *ATP6V0E1* | Aorta | rs55676951 | 1f | 0.223 |
| 17 | 7:116558567 | rs1997571 | 0.971 | 7:116551247 | *CAV1* | Aorta | rs11773845 | 1f | 0.553 |
| 18 | 8:11950572 | rs73195040 | | | *C8orf49, NEIL2* | Aorta | rs73195040 | 1f | 0.554 |
| 19 | 10:119666800 | rs7095308 | 0.996 | 10:119659975 | *INPP5F* | Right Ventricle | rs17099139 | 2b | 0.738 |
| 19 | 10:119666800 | rs7095308 | 0.996 | 10:119659975 | *GRK5* | Aorta | rs17099139 | 2b | 0.738 |
| 21 | 11:61847123 | rs2845572 | | | *INCENP* | Left Ventricle | rs2845572 | 1d | 0.997 |
| 21 | 11:61847123 | rs2845572 | | | *BEST1* | Aorta | rs2845572 | 1d | 0.997 |
| 21 | 11:61847123 | rs2845572 | 0.994 | 11:61848540 | *BEST1* | Aorta | rs2851682 | 1f | 0.554 |

| | | | | | | | | | |
|---|---|---|---|---|---|---|---|---|---|
| 21 | 11:61847123 | rs2845572 | 0.994 | 11:61848540 | *INCENP* | Left Ventricle | rs2851682 | 1f | 0.554 |
| 23 | 12:56716008 | rs2958149 | 0.977 | 12:56760705 | *RDH16* | Aorta | rs7313074 | 1f | 0.554 |
| 23 | 12:56716008 | rs2958149 | 0.977 | 12:56760705 | *HBCBP, GPR182* | Aorta | rs7313074 | 1f | 0.554 |
| 23 | 12:56716008 | rs2958149 | 0.977 | 12:56760705 | *ZBTB39* | Aorta | rs7313074 | 1f | 0.554 |
| 23 | 12:56716008 | rs2958149 | 0.977 | 12:56760705 | *NACA* | Aorta | rs7313074 | 1f | 0.554 |
| 23 | 12:56716008 | rs2958149 | 0.977 | 12:56760705 | *MYO1A* | Aorta | rs7313074 | 1f | 0.554 |
| 23 | 12:56716008 | rs2958149 | 0.977 | 12:56760705 | *TMEM194A, NAB2* | Aorta | rs7313074 | 1f | 0.554 |
| 23 | 12:56716008 | rs2958149 | 0.977 | 12:56760705 | *LRP1* | Left Ventricle | rs7313074 | 1f | 0.554 |
| 23 | 12:56716008 | rs2958149 | 0.977 | 12:56760705 | *TAC3* | Aorta | rs7313074 | 1f | 0.554 |
| 24 | 12:110577718 | rs113754228 | 0.805 | 12:110270728 | *C12orf76* | Aorta | rs11065612 | 1f | 0.554 |
| 24 | 12:110577718 | rs113754228 | 0.843 | 12:110284827 | *TCHP* | Aorta | rs3026444 | 1b | 0.204 |
| 24 | 12:110577718 | rs113754228 | 0.843 | 12:110284827 | *C12orf76* | Aorta | rs3026444 | 1b | 0.204 |
| 24 | 12:110577718 | rs113754228 | 0.843 | 12:110284827 | *IFT81* | Aorta | rs3026444 | 1b | 0.204 |
| 24 | 12:110577718 | rs113754228 | 0.843 | 12:110284827 | *ANAPC7* | Aorta | rs3026444 | 1b | 0.204 |
| 24 | 12:110577718 | rs113754228 | 0.817 | 12:110290196 | *IFT81* | Aorta | rs75013764 | 1b | 0.681 |
| 24 | 12:110577718 | rs113754228 | 0.957 | 12:110537870 | *VPS29, RAD9B* | Aorta | rs6606689 | 1d | 0.430 |
| 24 | 12:110577718 | rs113754228 | 0.927 | 12:110636898 | *FAM216A* | Left Ventricle | rs1106724 | 1f | 0.554 |
| 25 | 13:73946049 | rs1886512 | | | *KLF12* | Aorta | rs1886512 | 1f | 0.667 |
| 27 | 16:11594023 | rs7187498 | | | *LITAF* | Aorta | rs7187498 | 1b | 0.681 |
| 28 | 16:58423423 | rs7186158 | 0.813 | 16:58423031 | *NDRG4* | Left Ventricle | rs6499954 | 1f | 0.554 |
| 28 | 16:58423423 | rs7186158 | 0.813 | 16:58423032 | *NDRG4* | Left Ventricle | rs6499955 | 1f | 0.554 |
| 28 | 16:58423423 | rs7186158 | | | *NDRG4* | Left Ventricle | rs7186158 | 1f | 0.134 |
| 28 | 16:58423423 | rs7186158 | 0.847 | 16:58424541 | *NDRG4* | Left Ventricle | rs6499956 | 1f | 0.195 |
| 28 | 16:58423423 | rs9924805 | 0.97 | 16:58537285 | *GOT2* | Aorta | rs2243463 | 1f | 0.554 |
| 28 | 16:58423423 | rs9924805 | 0.97 | 16:58537285 | *PRSS54, GINS3* | Left Ventricle | rs2243463 | 1f | 0.554 |
| 28 | 16:58423423 | rs9924805 | 0.972 | 16:58540349 | *GOT2* | Aorta | rs246196 | 1f | 0.030 |
| 28 | 16:58423423 | rs9924805 | 0.972 | 16:58540349 | *PRSS54, GINS3* | Left Ventricle | rs246196 | 1f | 0.030 |
| 28 | 16:58423423 | rs9924805 | 0.973 | 16:58596263 | *SETD6* | Left Ventricle | rs9935054 | 1f | 0.554 |
| 28 | 16:58423423 | rs9924805 | 0.978 | 16:58596510 | *SETD6* | Left Ventricle | rs8049393 | 1f | 0.435 |
| 28 | 16:58423423 | rs9924805 | 0.978 | 16:58599977 | *SETD6* | Left Ventricle | rs2405860 | 1f | 0.553 |
| 28 | 16:58423423 | rs9924805 | 0.976 | 16:58600847 | *SETD6* | Left Ventricle | rs4496133 | 1b | 0.450 |
| 28 | 16:58423423 | rs9924805 | 0.978 | 16:58601258 | *SETD6* | Left Ventricle | rs12232402 | 1f | 0.554 |
| 28 | 16:58423423 | rs9924805 | 0.978 | 16:58601329 | *SETD6* | Left Ventricle | rs12232436 | 1f | 0.553 |
| 28 | 16:58423423 | rs9924805 | 0.978 | 16:58602967 | *SETD6* | Left Ventricle | rs7205071 | 1f | 0.554 |
| 28 | 16:58423423 | rs9924805 | 0.976 | 16:58603624 | *SETD6* | Left Ventricle | rs4784051 | 1f | 0.554 |
| 28 | 16:58423423 | rs9924805 | 0.962 | 16:58604864 | *SETD6* | Left Ventricle | rs13339147 | 1f | 0.554 |
| 28 | 16:58423423 | rs9924805 | 0.962 | 16:58605229 | *SETD6* | Left Ventricle | rs12597246 | 1f | 0.835 |
| 28 | 16:58423423 | rs9924805 | 0.962 | 16:58606534 | *SETD6* | Left Ventricle | rs1971073 | 1f | 0.554 |
| 28 | 16:58423423 | rs9924805 | 0.961 | 16:58606719 | *SETD6* | Left Ventricle | rs7196236 | 1f | 0.553 |
| 28 | 16:58423423 | rs9924805 | 0.961 | 16:58607004 | *SETD6* | Left Ventricle | rs7203887 | 1f | 0.554 |
| 28 | 16:58423423 | rs9924805 | 0.961 | 16:58607471 | *SETD6* | Left Ventricle | rs8061326 | 1c | 0.570 |
| 28 | 16:58423423 | rs9924805 | 0.961 | 16:58607641 | *SETD6* | Left Ventricle | rs8062272 | 1f | 0.554 |
| 28 | 16:58423423 | rs9924805 | 0.961 | 16:58607993 | *SETD6* | Left Ventricle | rs12149484 | 1f | 0.554 |
| 28 | 16:58423423 | rs9924805 | 0.958 | 16:58626368 | *NDRG4* | Left Ventricle | rs151814 | 1f | 0.554 |
| 28 | 16:58423423 | rs9924805 | 0.958 | 16:58627552 | *NDRG4* | Left Ventricle | rs154431 | 1f | 0.554 |

**Supplementary table S12.** Gene prioritization. Each method (Nearest gene, POPS, eQTL-Colocalisation, VEP and HI-C) gives one point; the gene with the highest score was selected as a candidate gene for each signal.

| Genomic Position | rsID | P | Nearest gene | POPS Selected gene | POPS Score | eQTL-Colocalisation GENE | PPH4 | VEP identified gene | HI-C genes | Ranking | Candidate genes |
|---|---|---|---|---|---|---|---|---|---|---|---|
| **PRIMARY SIGNALS** | | | | | | | | | | | |
| 1:2212668 | rs2503715 | 8.867E-09 | *FAAP20* | *SKI* | 0.862 | | | | | | *SKI, FAAP20* |
| 1:15857317 | rs61782193 | 1.775E-09 | *SPEN* | *HSPB7* | 0.591 | | | | *C1orf64, CLCNKB, FBLIM1* | 1b, 1f | *SPEN, HSPB7, C1orf64, CLCNKB, FBLIM1* |
| 1:40785289 | rs116015634 | 4.565E-11 | *KCNQ4* | *KCNQ4* | 0.407 | | | | | | *KCNQ4* |
| 1:45966433 | rs7520050 | 4.384E-11 | *MAST2* | *MAST2* | 0.499 | | | *MAST2* | *AKR1A1, MAST2, UQCRH, LRRC41, TSPAN1, PIK3R3, LURAP1, NSUN4* | 1b, 1f, 2b | *MAST2* |
| 1:61431476 | rs4915741 | 1.198E-17 | *NFIA* | *NFIA* | 1.171 | | | | | | *NFIA* |
| 1:162122046 | rs16827674 | 4.711E-10 | *NOS1AP* | *NOS1AP* | 0.991 | | | | | | *NOS1AP* |
| 1:168722662 | rs678629 | 1.473E-15 | *DPT* | *NME7* | 0.769 | | | | | | *DPT, NME7* |
| 2:36417085 | rs3821160 | 3.970E-08 | *LOC124907753* | *CRIM1* | 0.950 | | | | *CRIM1* | 1b, 1f | *CRIM1* |
| 2:178676675 | rs71023451 | 7.005E-11 | *TTN* | *TTN* | 2.714 | | | | | | *TTN* |
| 2:219637645 | rs635311 | 3.313E-08 | *SLC4A3* | *TUBA4A* | 0.535 | *ENSG00000267919* | 0.976 | *SLC4A3* | | | *SLC4A3* |
| 3:14231414 | rs4684185 | 4.027E-09 | *LSM3* | *WNT7A* | 0.094 | | | | | | *LSM, WNT7A* |
| 4:113523590 | rs6816233 | 1.757E-13 | *CAMK2D* | *CAMK2D* | 1.811 | | | | | | *CAMK2D* |
| 5:173213277 | rs55676951 | 9.563E-09 | *NKX2-5* | *NKX2-5* | 1.666 | | | | *ATP6V0E1* | 1f | *NKX2-5* |
| 6:36678191 | rs730506 | 1.262E-10 | *DINOL* | *CDKN1A* | 0.665 | | | | | | *DINOL, CDKN1A* |
| 6:117168041 | rs1880782 | 1.130E-25 | *LOC105377964* | *VGLL2* | 0.643 | *VGLL2* | 0.890 | | | | *VGLL2* |
| 6:118346359 | rs11153730 | 4.091E-19 | *SLC35F1* | *PLN* | 2.518 | | | | | | *SLC35F1, PLN* |
| 7:116558567 | rs1997571 | 1.190E-08 | *CAV1* | *CAV1* | 3.353 | | | | *CAV1* | 1f | *CAV1* |
| 8:11950572 | rs73195040 | 8.410E-11 | *LOC112268017* | *GATA4* | 1.554 | | | | *C8orf49, NEIL2* | 1f | *LOC112268017, GATA4, C8orf49, NEIL2* |
| 10:119666800 | rs7095308 | 1.664E-10 | *BAG3* | *BAG3* | 2.018 | | | | *INPP5F, GRK5* | 2b | *BAG3* |
| 11:2463573 | rs2074238 | 1.250E-27 | *TRPM5* | *KCNQ1* | 1.516 | *KCNQ1* | 0.984 | | | | *KCNQ1* |
| 11:61847123 | rs2845572 | 3.129E-08 | *FADS2* | *CPSF7* | 0.217 | | | | *INCENP, BEST1* | 1d, 1f | *FADS2, CPSF7, INCENP, BEST1* |
| 12:24442258 | rs7307613 | 7.305E-11 | *SOX5* | *SOX5* | 0.219 | | | | | | *SOX5* |
| 12:56716008 | rs2958149 | 1.778E-10 | *PRIM1* | *NAB2* | 0.685 | | | *NACA* | *RDH16, HBCBP, GRP182, ZBTB39, NACA, MYO1A, TMEM194A, NAB2, LRP1, TAC3* | 1f | *NAB2, NACA* |
| 12:110577718 | rs113754228 | 1.158E-12 | *PPTC7* | *ATP2A2* | 0.846 | | | | *C12orf76, TCHP, IFT81, ANAPC7, IFT81, VPS29, RAD9B, FAM216A* | 1b, 1d, 1f | *PPTC7, ATP2A2, C12orf76, TCHP, IFT81, ANAPC7, IFT81, VPS29, RAD9B, FAM216A* |
| 13:73946049 | rs1886512 | 4.098E-08 | *KLF12* | *KLF12* | 0.368 | *KLF12* | 0.957 | | *KLF12* | 1f | *KLF12* |
| 15:41958353 | rs1704407 | 9.164E-11 | *EHD4* | *EHD4* | 0.790 | | | | | | *EHD4* |
| 16:11594023 | rs7187498 | 2.638E-17 | *LITAF* | *LITAF* | 0.796 | *LITAF* | 0.976 | | *LITAF* | 1b | *LITAF* |
| 16:58581755 | rs9924805 | 1.909E-22 | *CNOT1* | *CNOT1* | 0.958 | | | | *GOT2, PRSS54, GINS3, SETD6, NDRG4* | 1b, 1c, 1f | *CNOT1* |
| 18:44844629 | rs1126225 | 7.486E-09 | *SETBP1* | *SETBP1* | 0.480 | | | | | | *SETBP1* |
| 19:3369574 | rs11085015 | 3.560E-09 | *NFIC* | *NFIC* | 0.607 | | | | | | *NFIC* |
| **SECONDARY SIGNALS** | | | | | | | | | | | |
| 1:2181138 | rs262692 | 2.995E-07 | *PRKCZ* | *SKI* | 0.862 | | | | | | *SKI, PRKCZ* |
| 1:169096038 | rs1200119 | 1.153E-09 | *DPT* | *NME7* | 0.769 | | | | | | *DPT, NME7* |
| 1:169119441 | rs2143290 | 2.261E-08 | *ATP1B1* | *NME7* | 0.769 | | | | | | *ATPB1, NME7* |
| 2:178901321 | rs7602042 | 3.021E-07 | *CCDC141* | *TTN* | 2.714 | | | | | | *CCDC141, TTN* |
| 6:117303435 | rs210966 | 2.346E-13 | *ROS1* | *VGLL2* | 0.643 | | | | | | *ROS1, VGLL2* |
| 16:58423423 | rs7186158 | 1.125E-09 | *LINC02137* | *CNOT1* | 0.958 | | | | *NDRG4* | 1f | *LINC02137, CNOT1, NDRG4* |

### **Supplementary table S13.** OMIM and MGI lookup of candidate genes.

| Loci | Analyses | Gene | MGI Associations in mouse model | MGI Associations with human disease | OMIM Function/ Procces involvement | OMIM Gene-Phenotype Relationships |
|---|---|---|---|---|---|---|
| 1 | NEAR, GC | *FAAP20* | | | Fanconi anemia | |
| 1 | POPS | *SKI* | CV | | neural tube development and muscle differentiation | Shprintzen-Goldberg craniosynostosis syndrome (SGS) |
| 1 | NEAR | *PRKCZ* | | | PKC regluation | |
| 2 | NEAR | *SPEN* | CV | | involved in chromatin remodeling | Radio-Tartaglia syndrome |
| 2 | POPS | *HSPB7* | CV, HF | | CARDIOVASCULAR HEAT-SHOCK PROTEIN | |
| 2 | HI-C | *C1orf64* | | | estrogen receptor | |
| 2 | HI-C | *CLCNKB* | CV, ECG | CV, ECG | chloride channels | Bartter syndrome |
| 2 | HI-C | *FBLIM1* | | | cell shape modulation | |
| 3 | NEAR, POPS, GC | *KCNQ4* | | | Potassium channels | Deafness |
| 4 | NEAR, POPS, VEP, HI-C, GC | *MAST2* | | | serine/threonine kinase activity | |
| 5 | NEAR, POPS, GC | *NFIA* | | | cellular transcription factors | Brain malformations with or without urinary tract defects |
| 6 | NEAR, POPS, GC | *NOS1AP* | CV, ECG | | regulates several cellular processes | Nephrotic syndrome |
| 7 | NEAR, GC | *DPT* | | | estrogen-responsive clonal tumors | |
| 7 | NEAR, GC | *ATP1B1* | CV, ECG | CV | maintains ionic homeostasis | Blood pressure regulation |
| 7 | POPS | *NME7* | | | centralspindlin complex | |
| 8 | POPS, HI-C, GC | *CRIM1* | CV | | growth factors implicated in motor neuron differentiation | |
| 9 | NEAR, POPS | *TTN* | CV | CV, HF | muscle assembly | Cardiomyopathy |
| 9 | NEAR | *CCDC141* | | | developing nervous system | |
| 10 | NEAR, VEP, GC | *SLC4A3* | CV | | encodes an electroneutral Cl-/HCO3- exchanger | Short QT syndrome |
| 11 | NEAR, GC | *LSM3* | | | pre-mRNA splicing | |
| 11 | POPS | *WNT7A* | CV | | limb development | Santos syndrome/ Fuhrmann syndrome/ Ulna and fibula, absence of |
| 12 | NEAR, POPS, GC | *CAMK2D* | CV | | dilated cardiomyopathy | |
| 13 | NEAR, POPS | *NKX2-5* | CV, ECG | CV, ECG, HF | cardiac development | Atrial septal defect/ Conotruncal heart malformations/ … |
| 14 | NEAR, GC | *DINOL* | | | | |
| 14 | POPS, GC | *CDKN1A* | | | cellular response to DNA damage | |
| 15 | NEAR, GC | *ROS1* | | | encodes a protein tyrosine kinase receptor | |
| 15 | POPS, COLOC, GC | *VGLL2* | | | cardiac myocytes | |
| 16 | NEAR, GC | *SLC35F1* | | | nucleotide-sugar transporter | |
| 16 | POPS | *PLN* | CV | CV, HF | controls cellular calcium levels | Cardiomyopathy, dilated |
| 17 | NEAR, POPS, HI-C, GC | *CAV1* | CV, HF | CV | endothelium and other cells in the lung | Lipodystrophy/ Pulmonary hypertension |
| 18 | NEAR | *LOC112268017* | | | | |
| 18 | POPS | *GATA4* | CV | CV, HF | involved in heart formation | Atrioventricular septal defect / Tetralogy of Fallot/ … |
| 18 | HI-C | *C8orf49* | | | - | - |
| 18 | HI-C | *NEIL2* | | | global genome repair | |
| 19 | NEAR, POPS, GC | *BAG3* | CV, HF | CV, HF | inhibit Hsc70 chaperone activity | Cardiomyopathy/ Charcot-Marie-Tooth disease/ Myopathy … |
| 20 | POPS, COLOC, GC | *KCNQ1* | CV, ECG | CV, ECG | modulate action potential duration in cardiac myocytes | Long QT syndrome/ Short QT syndrome/ atrial fibrillation/ … |
| 21 | NEAR, GC | *FADS2* | | | encode deduced 444-amino acid proteins | |
| 21 | POPS | *CPSF7* | | | regulates alternative polyadenylation | |
| 21 | HI-C | *INCENP* | | | coordinate chromosome segregation | |
| 21 | HI-C | *BEST1* | | | vitelliform macular dystrophy | Bestrophinopathy/ cataract/ Macular dystrophy/ Retinitis … |
| 22 | NEAR, POPS, GC | *SOX5* | | | regulation of chondrogenesis and development of nervous system | Lamb-Shaffer syndrome |
| 23 | POPS, HI-C | *NAB2* | | | myelination | |
| 23 | VEP, HI-C, GC | *NACA* | CV | | bound ubiquitously to nascent polypeptides | |
| 24 | NEAR | *PPTC7* | CV | | Protein phosphatase | |
| 24 | POPS | *ATP2A2* | CV, HF | CV | cation pumps | Darier disease/ Rhabdomyolysis/ Acrokeratosis verruciformis |
| 24 | HI-C | *C12orf76* | | | - | - |
| 24 | HI-C | *TCHP* | | | regulates ciliogenesis | |
| 24 | HI-C | *IFT81* | CV | CV | ciliogenesis in human cells | Short-rib thoracic dysplasia |
| 24 | HI-C | *ANAPC7* | CV | | anaphase-promoting complex | Ferguson-Bonni neurodevelopmental syndrome |
| 24 | HI-C | *IFT81* | CV | CV | anterograde transport from the base to the tip of the cilium | Short-rib thoracic dysplasia |
| 24 | HI-C | *VPS29* | | | endosomal-to-Golgi retrieval of membrane proteins | |
| 24 | HI-C | *RAD9B* | | | testicular tumors | |
| 24 | HI-C | *FAM216A* | | | - | - |
| 25 | NEAR, POPS, COLOC, HI-C, GC | *KLF12* | | | AP2-alpha transcriptional silencer | |
| 26 | NEAR, POPS | *EHD4* | | | | |
| 27 | NEAR, POPS, COLOC, HI-C, GC | *LITAF* | | | peripheral nerves and Schwann cells | Charcot-Marie-Tooth disease |
| 28 | NEAR, GC | *LINC02137* | | | - | - |
| 28 | NEAR, POPS, GC | *CNOT1* | CV, ECG | | mediates transcriptional repression | Vissers-Bodmer syndrome/ Holoprosencephaly |
| 28 | HI-C | *NDRG4* | CV | | expression in primary human aortic smooth muscle cells | |
| 29 | NEAR, POPS, GC | *SETBP1* | | | | Intellectual developmental disorder/ Schinzel-Giedion midface retraction syndrome |
| 30 | NEAR, POPS, GC | *NFIC* | CV, ECG | | factors for adenovirus DNA replication | |

**Supplementary table S14.** Lookup of SNVs and proxies in the GWAS catalog for reported associations with HF or ECG traits. When there are two $R^2$ values the first one corresponds to the proxy of HF association, the second one to the proxy of ECG trait association; lead variants don’t have corresponding $R^2$ values.

| Genomic position | rsID | P | Candidate genes | HF Association | ECG trait association | $R^2$ |
| --- | --- | --- | --- | --- | --- | --- |
| **PRIMARY SIGNALS** | | | | | | |
| 1:2212668 | rs2503715 | 8.867E-09 | *SKI, FAAP20* | | LEAD VARIANT | |
| 1:15857317 | rs61782193 | 1.775E-09 | *HSPB7, C1orf64, CLCNKB, F*[illegible] | rs3961710 | rs4307563 | 0.637, 0.633 |
| 1:40785289 | rs116015634 | 4.565E-11 | *KCNQ4* | | LEAD VARIANT | |
| 1:45966433 | rs7520050 | 4.384E-11 | *MAST2* | rs666720 | rs1707334 | 0.393, 0.803 |
| 1:61431476 | rs4915741 | 1.198E-17 | *NFIA* | rs1997997 | LEAD VARIANT | 0.862 |
| 1:162122046 | rs16827674 | 4.711E-10 | *NOS1AP* | | rs6677140 | 0.979 |
| 1:168722662 | rs678629 | 1.473E-15 | *DPT, NME7* | | rs545833 | 0.996 |
| 2:36417085 | rs3821160 | 3.970E-08 | *CRIM1* | rs68111949 | LEAD VARIANT | 0.685 |
| 2:178676675 | rs71023451 | 7.005E-11 | *TTN* | rs2562845 | rs2042995 | 0.691, 0.796 |
| 2:219637645 | rs635311 | 3.313E-08 | *SLC4A3* | | LEAD VARIANT | |
| 3:14231414 | rs4684185 | 4.027E-09 | *LSM, WNT7A* | LEAD VARIANT | rs55834511 | 0.15 |
| 4:113523590 | rs6816233 | 1.757E-13 | *CAMK2D* | rs17620390 | LEAD VARIANT | 0.811 |
| 5:173213277 | rs55676951 | 9.563E-09 | *NKX2-5* | rs2277923 | rs255296 | 0.116, 0.522 |
| 6:36678191 | rs730506 | 1.262E-10 | *DINOL, CDKN1A* | rs4151702 | LEAD VARIANT | 1 |
| 6:117168041 | rs1880782 | 1.130E-25 | *VGLL2* | | rs1848404 | 0.988 |
| 6:118346359 | rs11153730 | 4.091E-19 | *SLC35F1, PLN* | LEAD VARIANT | LEAD VARIANT | |
| 7:116558567 | rs1997571 | 1.190E-08 | *CAV1* | rs11773845 | LEAD VARIANT | 0.98 |
| 8:11950572 | rs73195040 | 8.410E-11 | [illegible]*12268017, GATA4, C8orf49, NEIL2* | | LEAD VARIANT | |
| 10:119666800 | rs7095308 | 1.664E-10 | *BAG3* | LEAD VARIANT | rs17617337 | 0.695 |
| 11:2463573 | rs2074238 | 1.250E-27 | *KCNQ1* | | LEAD VARIANT | |
| 11:61847123 | rs2845572 | 3.129E-08 | [illegible]*ADS2, CPSF7, INCENP, BEST1* | | rs138766446 | 0.933 |
| 12:24442258 | rs7307613 | 7.305E-11 | *SOX5* | | LEAD VARIANT | |
| 12:56716008 | rs2958149 | 1.778E-10 | *NAB2, NACA* | | LEAD VARIANT | |
| 12:110577718 | rs113754228 | 1.158E-12 | *TCHP, IFT81, ANAPC7, IFT81, VPS29, RAD9B,* [illegible] | | rs12315174 | 0.923 |
| 13:73946049 | rs1886512 | 4.098E-08 | *KLF12* | rs17061696 | LEAD VARIANT | 0.835 |
| 15:41958353 | rs1704407 | 9.164E-11 | *EHD4* | | | |
| 16:11594023 | rs7187498 | 2.638E-17 | *LITAF* | | LEAD VARIANT | |
| 16:58581755 | rs9924805 | 1.909E-22 | *CNOT1* | | rs950843 | 1 |
| 18:44844629 | rs1126225 | 7.486E-09 | *SETBP1* | | LEAD VARIANT | |
| 19:3369574 | rs11085015 | 3.560E-09 | *NFIC* | | LEAD VARIANT | |
| **SECONDARY SIGNALS** | | | | | | |
| 1:2181138 | rs262692 | 2.995E-07 | *SKI, PRKCZ* | | | |
| 1:169096038 | rs1200119 | 1.153E-09 | *DPT, NME7* | | rs1200130 | 0.748 |
| 1:169119441 | rs2143290 | 2.261E-08 | *ATPB1, NME7* | | rs10919062 | 0.98 |
| 2:178901321 | rs7602042 | 3.021E-07 | *CCDC141, TTN* | rs7564756 | rs955738 | 0.398,0.568 |
| 6:117303435 | rs210966 | 2.346E-13 | *ROS1, VGLL2* | | rs210967 | 0.49 |
| 16:58423423 | rs7186158 | 1.125E-09 | *LINC02137, CNOT1, NDRG4* | | LEAD VARIANT | |

**Supplementary table S15.** Lead SNVs of GWAS with non-censored subjects.

| Genomic Position | Reference Allele | Effect Allele | MAF | Beta | P | GWAS Catalog associations | Candidate Genes |
|---|---|---|---|---|---|---|---|
| **1:40785289** | C | T | 0.023 | -0.079 | 6.02E-09 | ECG | *KCNQ4* |
| **1:61429037** | G | A | 0.658 | -0.031 | 5.13E-13 | ECG, HF | *NFIA* |
| **1:168722662** | A | G | 0.264 | 0.029 | 5.13E-10 | ECG | *DPT, NME7* |
| **2:178676675** | A | AG | 0.183 | -0.038 | 7.55E-13 | ECG, HF | *TTN* |
| **6:117167344** | C | A | 0.396 | 0.031 | 9.58E-14 | ECG | *VGLL2* |
| **6:118346359** | T | C | 0.492 | 0.032 | 1.29E-14 | ECG, HF | *SLC35F1, PLN* |
| **8:11950572** | T | C | 0.285 | 0.026 | 1.90E-08 | ECG | *LOC112268017, GATA4, C8orf49, NEIL2* |
| **11:2463573** | T | C | 0.912 | 0.059 | 1.67E-16 | ECG | *KCNQ1* |
| **16:11614605** | C | T | 0.432 | -0.025 | 3.76E-09 | ECG | *LITAF* |
| **16:58560436** | AT | A | 0.739 | 0.033 | 4.36E-12 | ECG | *CNOT1* |
